# Daily step and resting heart-rate distributions are consistent markers of geographically varying diabetes and hypertension risk

**DOI:** 10.64898/2026.12.23.26371407

**Authors:** Debangan Dey, Rahul Ghosal, Indranil Sahoo

**Affiliations:** Department of Statistics, Texas A&M University, College Station, TX, USA; Department of Epidemiology and Biostatistics, Arnold School of Public Health, University of South Carolina, Columbia, SC, USA; Department of Mathematics and Statistics, Virginia Commonwealth University, Richmond, VA, USA

**Author notes:** Corresponding author: Debangan Dey. Co-senior authors (Rahul Ghosal, Indranil Sahoo).

## Abstract

Wearable devices record daily steps and heart rate, yet cohort studies typically reduce a year of these records to a single average, ignoring how a person’s days differ. We studied 26,658 adults in the *All of Us* Research Program with a year of Fitbit data and linked electronic health records. Cox models used each person’s distributions of daily steps and daily resting heart rate, and accounted for spatial variation in baseline risk between states. During follow-up, 690 of 22,833 participants at risk developed type 2 diabetes, and 1,354 of 12,908 developed hypertension. Each 1,000 additional steps on every day was associated with a 10% lower hazard of type 2 diabetes and a 4% lower hazard of hypertension. For diabetes, the least active fifth of days carried most of this association. A resting heart rate 10 beats per minute higher was associated with a 60% higher hazard of type 2 diabetes and a 21% higher hazard of hypertension, and heart rate during sleep carried these associations. Baseline risk differed between states, and state deprivation and temperature accounted for 41% to 50% of this variation. Both associations were consistent across states and health systems, so step targets may transfer across US regions.

## Introduction

Type 2 diabetes and hypertension are among the most common chronic conditions in the United States (US). Between August 2021 and August 2023, 15.8% of US adults had diabetes^1^. This figure combines the 11.3% of adults who reported a diagnosis with a further 4.5% who had no diagnosis but met the laboratory criteria in the survey’s blood tests. In the same period, 47.7% of adults had hypertension, defined as a blood pressure of at least 130*/*80 mm Hg or current use of blood-pressure medication^2^. Two characteristics of a person relate to the risk of both conditions. The first is behavioural. People with high physical activity (PA) had a 35% lower risk of type 2 diabetes than people with low PA ^3^. The second is physiological. Resting heart rate (RHR) is set mainly by the autonomic nervous system, and a higher RHR has been linked with cardiovascular and all-cause mortality ^4^. Each 10 beats per minute (bpm) of RHR was associated with a 20% higher risk of type 2 diabetes ^5^ and an 11% higher risk of hypertension ^6^.

Wearable devices now measure both characteristics under free-living conditions. A consumer wearable records heart rate and steps, a measure of PA, every minute for years. The *All of Us* Research Program links such records to electronic health records (EHRs) for tens of thousands of participants across the US^7,8^. Earlier analyses of these data found a lower incidence of type 2 diabetes, hypertension and other chronic diseases among participants with more daily steps ^9–11^. However, these analyses summarized each person’s PA by the average number of daily steps. A phenome-wide analysis found stronger associations when the average covered a longer window, up to a year ^12^, but each window was still reduced to its mean. The cohort evidence on RHR has the same limit, because RHR was typically measured at a baseline examination ^5,6^. Years of daily records are therefore reduced to one number per person.

An average hides how a person’s days differ from one another. Two people with an average of 7,000 steps a day can have very different weeks. For example, one walks about 7,000 steps every day, and the other alternates busy days with nearly sedentary days. A distributional representation, such as the quantile function, keeps this information^13,14^. It sorts a person’s days and gives the step count at each rank, from the least active day to the most active day. Statistical tools now exist to relate such quantile functions to health outcomes, including time-to-event outcomes^14–16^. RHR also varies from day to day within a person^17^, so the same representation applies to RHR. It remains unknown which part of either distribution relates to incident disease. For example, the risk may follow a person’s least active days, or the days with the highest RHR.

A person’s environment can also shape the risk of both conditions. Diabetes is most common in a belt of southern states, and this pattern follows area-level income and education ^18,19^. The geography of chronic disease tracks social rather than genetic risk^20^. PA also differs between states^21^, and it follows the local environment, such as access to parks^22^. This geography raises two questions for prevention. The first is how much of the regional difference in baseline risk follows area deprivation and climate. The second is whether the associations of PA and RHR with disease are the same in every region. A national step target serves every region only if the PA association holds in each one. Likewise, RHR can flag people at risk across the country only if its association does not depend on where people live. We therefore hypothesized that the associations of PA and RHR with disease are the same across US states, whereas baseline risk differs between states.

In this study, we analysed 26,658 *All of Us* participants with a year of Fitbit data and linked EHRs. We had three aims. First, we investigated the associations of the distributions of daily steps and daily RHR with incident type 2 diabetes and hypertension, in a Cox model with a state-level spatial effect. Second, we characterized how much of the state differences in baseline risk followed state deprivation and temperature. Third, we formally tested whether the associations of the first aim were the same across states.

## Results

### Study samples

The base cohort included 26,658 participants with at least 30 valid days of Fitbit data in the exposure year, linked EHRs and follow-up after a one-year landmark (Supplementary Fig. 1). Each outcome had its own risk set, and people with the disease before the landmark were excluded. After excluding 3,825 participants with diabetes by the landmark, the type 2 diabetes risk set included 22,833 participants. Over 74,095 person-years, 690 of them developed type 2 diabetes. Hypertension was more common at baseline, so 13,750 participants were excluded and 12,908 remained. Of these, 1,354 developed hypertension over 46,369 person-years. In total, 12,482 participants were in both risk sets (Table 1). We summarized each person’s year of daily steps by its quantile function (Fig. 1B,C). For example, the value at level 0.1 describes a person’s low days, and the value at level 0.9 describes their busy days. We did the same for daily RHR.

**Figure 1:**
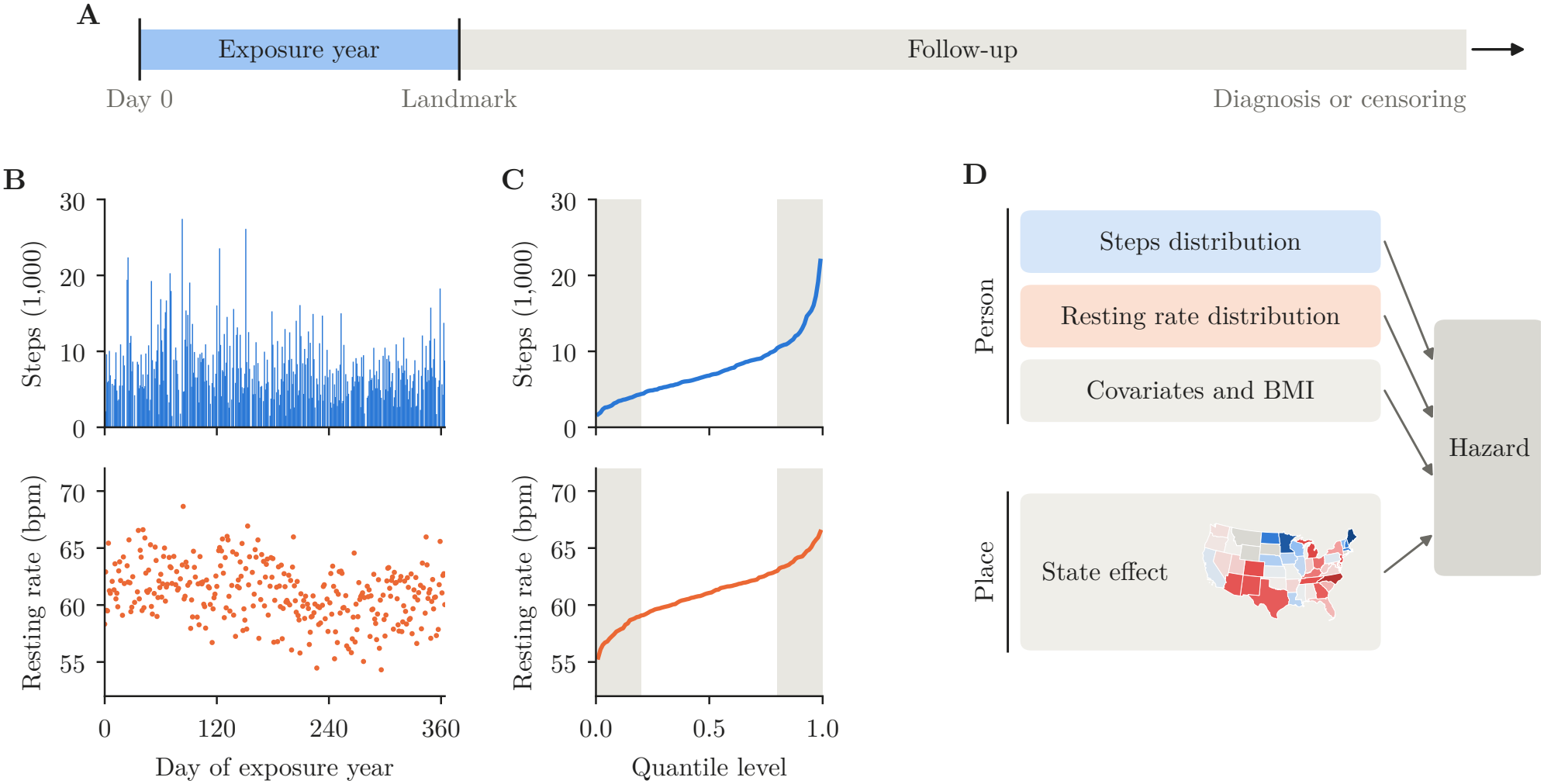
Study design and model. **A**, Landmark design. Exposures come from the first year of Fitbit data, and incident disease is counted after the landmark. **B**, Daily steps and daily resting heart rate of one simulated participant. **C**, The same days as quantile functions. Shaded areas mark the lowest and highest 20% of days. **D**, The survival model. Both quantile functions, covariates and body mass index (BMI) describe the person. A spatially structured state effect describes where the person lives. Baseline hazards are stratified by electronic health record (EHR) site.

**Table 1:**
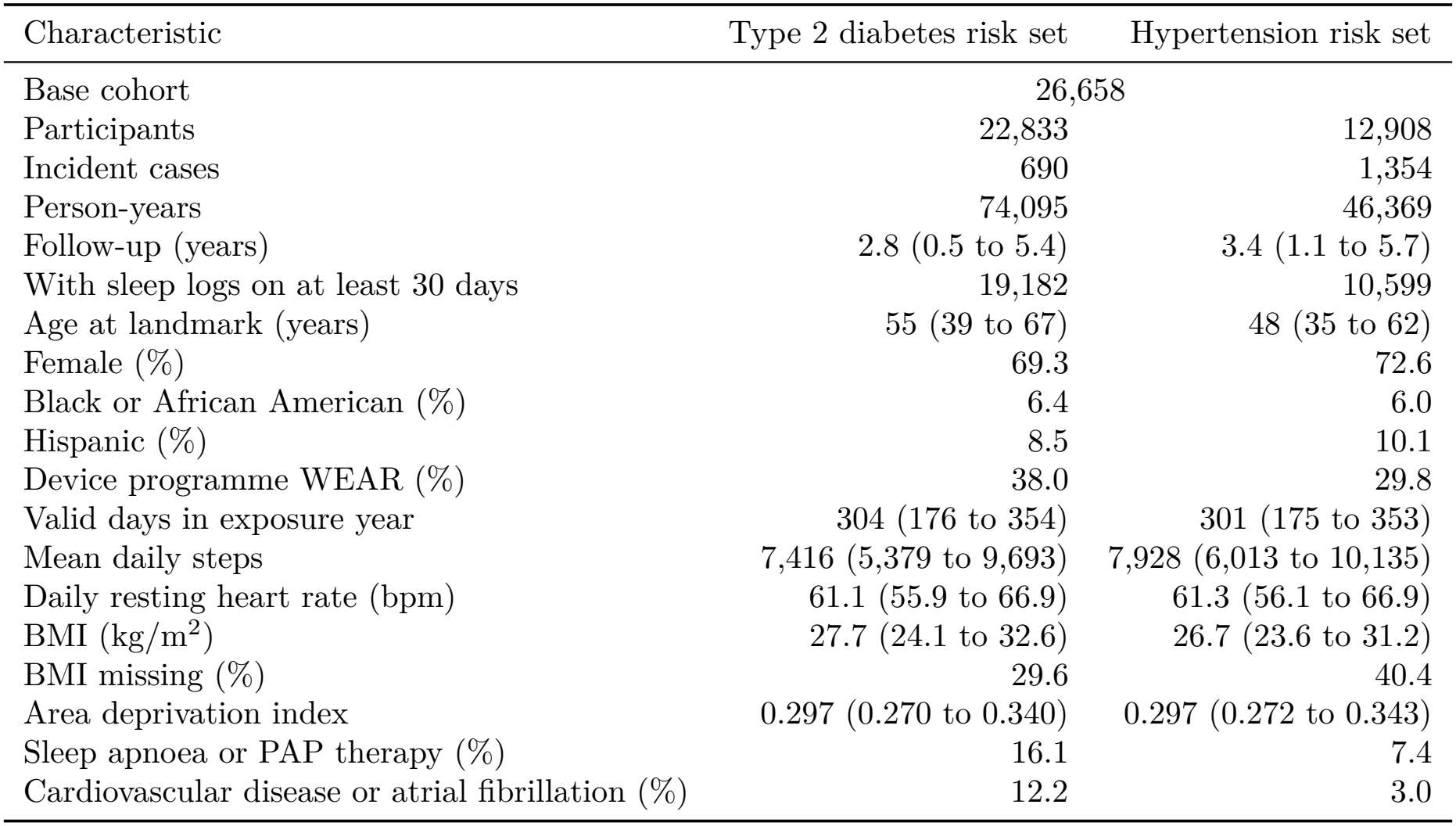
Characteristics of the base cohort and the two risk sets. Values are medians (interquartile range) or percentages. Each risk set excludes participants with the disease by the landmark. BYOD, Bring Your Own Device programme, in which participants shared data from their own Fitbit. WEAR, Wearables Enhancing *All of Us* Research study, in which the program gave participants a Fitbit. BMI, body mass index. Counts from 1 to 20 are not shown.

### Steps on the least active days

In the main model, each 1,000 additional steps on every day was associated with a lower hazard of type 2 diabetes (hazard ratio (HR) 0.904, 95% confidence interval (CI) (0.864, 0.946)). Besides the step distribution, the model included the distribution of daily RHR (Fig. 1D). It adjusted for age, sex at birth, race, Hispanic ethnicity, device programme (own Fitbit or one provided by the program), income, education, employment, retirement and body mass index (BMI). Baseline hazards were stratified by EHR site, and a state random effect captured differences in baseline risk between states. The association came mainly from a person’s least active days (Fig. 2A). Adding 1,000 steps to the least active 20% of days gave an HR of 0.905 (0.844, 0.971), almost the same as adding them to every day. The same change on the most active 20% of days gave an HR of 0.974 (0.939, 1.011).

**Figure 2:**
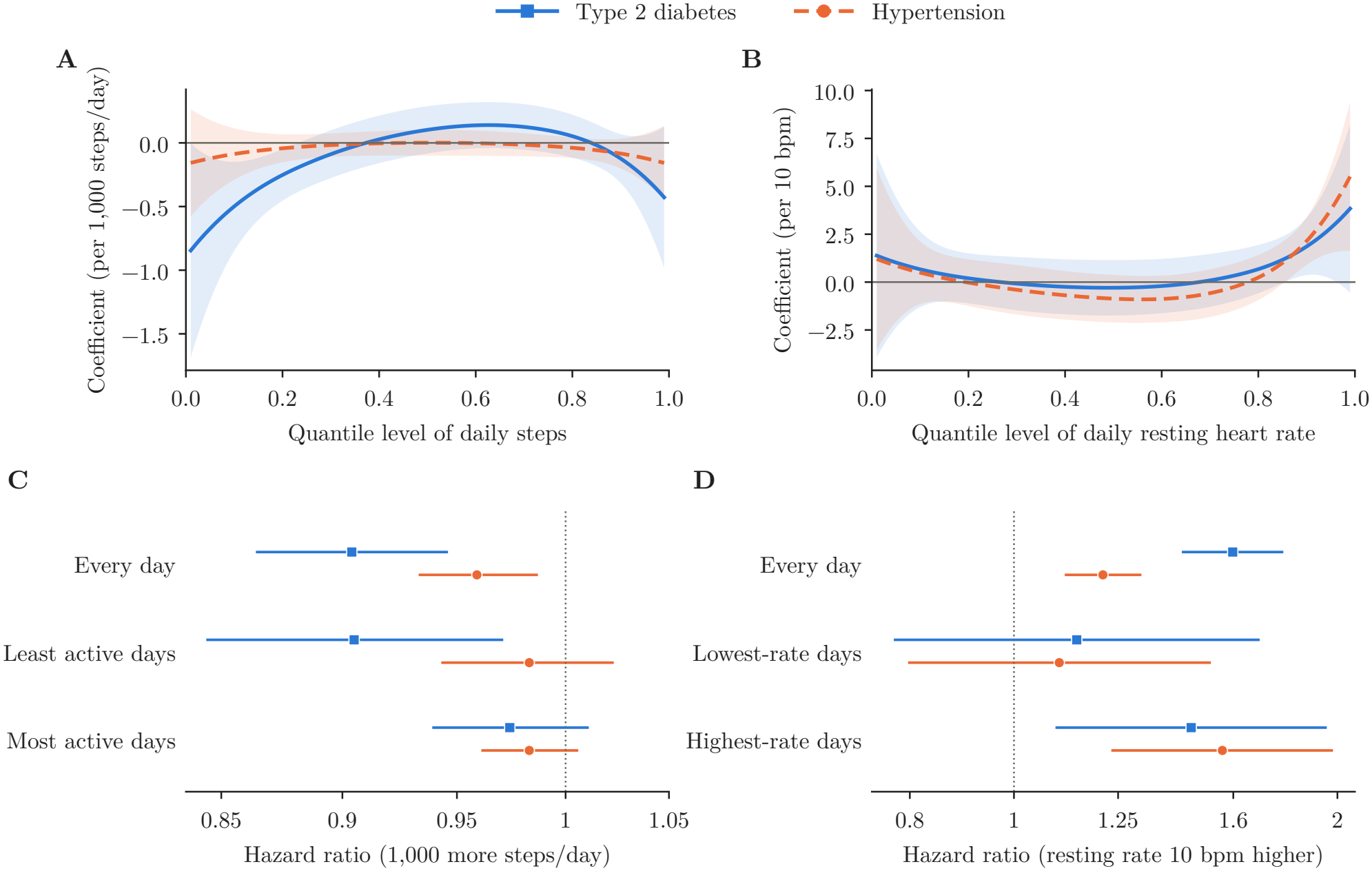
Daily steps, daily resting heart rate and incident disease. **A**, Coefficient function of the step quantile function, per 1,000 steps/day, with 95% pointwise bands. A negative value at level *p* means that more steps on the days at that rank go with lower risk. **B**, Coefficient function of the quantile function of daily resting heart rate, per 10 beats per minute (bpm). **C**, Hazard ratios for 1,000 more steps on every day, on the least active 20% of days and on the most active 20% of days. **D**, Hazard ratios for a daily resting heart rate 10 bpm higher on every day, on the 20% of days with the lowest rate and on the 20% with the highest rate. Bars are 95% confidence intervals. Each outcome has one main model with both quantile functions, covariates, body mass index and a state effect, stratified by electronic health record site (Fig. 1D). Type 2 diabetes, 22,833 participants and 690 events. Hypertension, 12,908 participants and 1,354 events.

For hypertension, the HR was 0.959 (0.933, 0.987) for 1,000 additional steps on every day. No single part of the step distribution dominated, with HRs of 0.983 for both the least active and the most active 20% of days (Fig. 2C). The step estimates changed little when RHR entered the model. With BMI but without RHR in the model, the HRs were 0.899 for diabetes and 0.950 for hypertension. Without adjusting for BMI, the step associations were stronger (Supplementary Note 4), in line with BMI lying partly on the pathway from activity to disease. Removing the state effect did not change the exposure estimates (diabetes step HR 0.900 with the state effect and 0.899 without).

### Daily resting heart rate

We defined daily RHR as the 5th percentile of each day’s minute-level heart rate, a daily minimum that is robust to single low readings. To check when this minimum occurred, we used the 19,182 participants in the diabetes risk set with at least 30 days of sleep logs. On these days, the sleep window covered 30% of a day’s heart-rate minutes but held 75% of the minutes at or below the daily RHR (medians across participants). For 86% of participants, most of these minutes fell in the sleep window on an average day. Daily RHR lay 1.0 bpm above the 5th percentile of the same day’s sleeping minutes and 4.4 bpm below that of its waking minutes. Across participants, it correlated with the sleeping value at r = 0.98, and the hypertension risk set gave the same results (Supplementary Table 14). We also compared daily RHR with five other definitions of resting, sleeping and waking heart rate, each entered alone with one degree of freedom. Daily RHR gave the largest likelihood ratio, 84.6 against 67.0 to 76.2 for diabetes and 28.3 against 18.6 to 26.9 for hypertension (Supplementary Table 13).

A daily RHR higher by 10 bpm on every day was associated with a higher hazard of type 2 diabetes (HR 1.60, CI (1.43, 1.78)) and of hypertension (HR 1.21, CI (1.12, 1.31)). The estimates are displayed in Fig. 2B,D. For diabetes, the person’s mean daily RHR over the year captured this association, and the shape of the distribution added no information (P = 0.54). For hypertension, the shape mattered (P = 0.002). There, an RHR higher by 10 bpm on the 20% of days with the highest values gave an HR of 1.56 (1.23, 1.98). The same change on the 20% of days with the lowest values gave an HR of 1.10 (0.80, 1.53), which was not significant.

### Heart rate during sleep and wake

We next asked whether heart rate during sleep or heart rate during wake carried the RHR association. With the Fitbit sleep log, we classified each heart-rate minute of the exposure year as sleeping or waking. Each participant then had two values rather than a daily series. Sleep heart rate was the median of all sleeping minutes in the year, and wake heart rate was the median of all waking minutes. Only Fig. 3A uses the full distribution of sleeping minutes.

**Figure 3:**
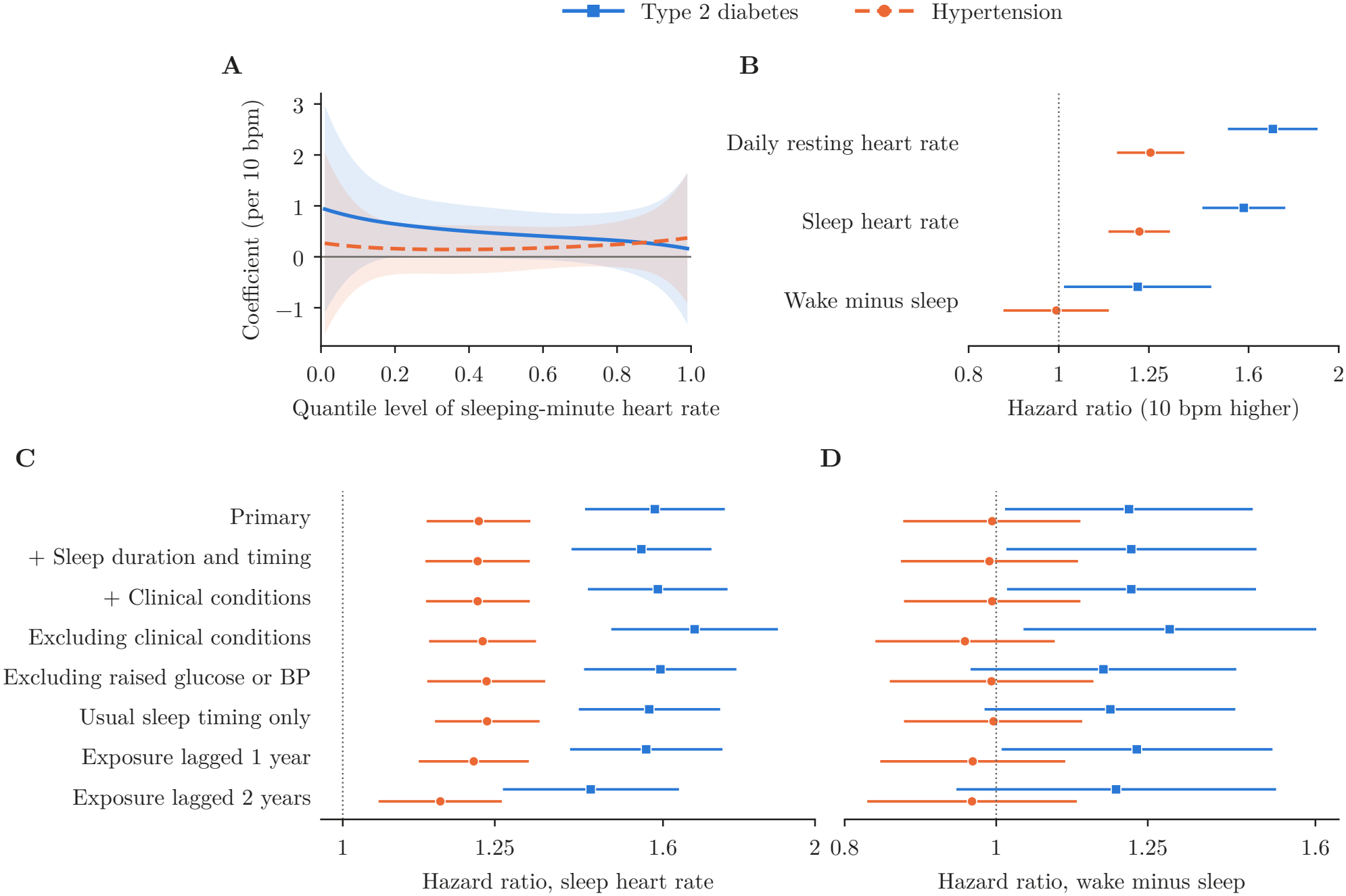
Heart rate during sleep and wake. **A**, Coefficient function of the quantile function of heart rate over all sleeping minutes in the exposure year, per 10 beats per minute (bpm), with 95% pointwise bands. The model also includes the wake minus sleep difference and mean daily steps. **B**, Hazard ratios per 10 bpm for daily resting heart rate (main exposure model) and for its two parts entered together: sleep heart rate (median of sleeping minutes) and the wake minus sleep difference (median of waking minus median of sleeping minutes). **C**, **D**, The two parts under sensitivity analyses. Clinical conditions are sleep apnoea or positive airway pressure therapy, heart-rate-lowering drugs, cardiovascular disease or atrial fibrillation, and thyroid disease (adjusted) or the first three (excluded). Raised glucose is glycated haemoglobin of at least 5.7% or fasting glucose of at least 100 mg/dL for type 2 diabetes. Raised blood pressure (BP) is a median of at least 130*/*80 mm Hg for hypertension. Usual sleep timing keeps sleep midpoints between 00:00 and 08:00. Lagged models drop the first 1 or 2 years of follow-up. All models adjust for the step distribution, covariates and body mass index, stratified by electronic health record site. Participants with at least 30 sleep-classified days: 19,182 (544 type 2 diabetes events) and 10,599 (1,092 hypertension events). Bars are 95% confidence intervals.

Wake heart rate was 13 bpm higher on average, and the two were strongly correlated (r = 0.85). We therefore entered sleep heart rate together with the wake minus sleep difference, which was almost uncorrelated with sleep heart rate (r = *−*0.15 for the diabetes and *−*0.20 for the hypertension risk set). Each HR then describes one part with the other held fixed. These models adjusted for the step distribution, the covariates and BMI, with EHR-site strata. They included the 19,182 participants with at least 30 sleep-classified days in the diabetes risk set (544 events) and 10,599 in the hypertension risk set (1,092 events).

Sleep heart rate carried the association for both outcomes (Fig. 3B). Per 10 bpm, the HR was 1.58 (1.43, 1.75) for type 2 diabetes and 1.22 (1.13, 1.32) for hypertension. In the same participants, the HRs for daily RHR were 1.70 and 1.26. A larger wake minus sleep difference was associated with type 2 diabetes (HR per 10 bpm 1.22, CI (1.01, 1.46)), but this estimate did not pass correction for multiple testing (Holm-adjusted P = 0.071). It was not associated with hypertension (0.99, CI (0.87, 1.13)). Beyond its level, the shape of a person’s sleeping heart-rate distribution added little (Fig. 3A). These estimates held in the sensitivity analyses described below (Fig. 3C,D).

### Baseline risk differs between states and follows deprivation

Baseline risk of type 2 diabetes differed between states (likelihood-ratio test of the state effect, P = 0.001). Two randomly chosen states differed by a median HR of 1.51. Neighbouring states were no more alike than distant ones (test of spatial structure, P = 0.42). For hypertension, states differed less (median HR 1.24, P *<* 0.001).

We then checked whether the cohort, made up of volunteers who chose to share Fitbit data, reproduced the known geography of both conditions. Without EHR-site strata, state HRs for type 2 diabetes correlated with age-adjusted state diabetes prevalence from the Centers for Disease Control and Prevention (CDC) (Spearman r = 0.45, P = 0.003). State HRs for hypertension correlated with age-adjusted prevalence of high blood pressure (r = 0.49, P = 0.003). The correlations were weaker with EHR-site strata (0.38 and 0.32), because the strata absorb differences between health systems (Supplementary Fig. 2).

To describe these differences, we regressed each state’s baseline log HR on the state means of area deprivation and temperature, in a second step outside the survival model (Methods). This step used the 44 states with more than 20 participants for diabetes and 37 for hypertension, weighted by the number of participants. Deprivation and temperature together accounted for 41% of the between-state variation for diabetes (*F*_2,41_ = 14.4, P *<* 0.001) and 50% for hypertension (*F*_2,34_ = 17.0, P *<* 0.001). Deprivation accounted for most of this, with 41% on its own for diabetes and 28% for hypertension. For hypertension, temperature explained nothing on its own but added to deprivation, with higher risk in colder states. The fitted values of this regression give the part of each state’s risk that deprivation and temperature predict. This part was highest along the Gulf Coast, from Texas to Florida (Fig. 4B). Without participant weights, the shares were smaller (22% and 10%), because small states with uncertain estimates then count as much as large ones (Supplementary Table 4).

**Figure 4:**
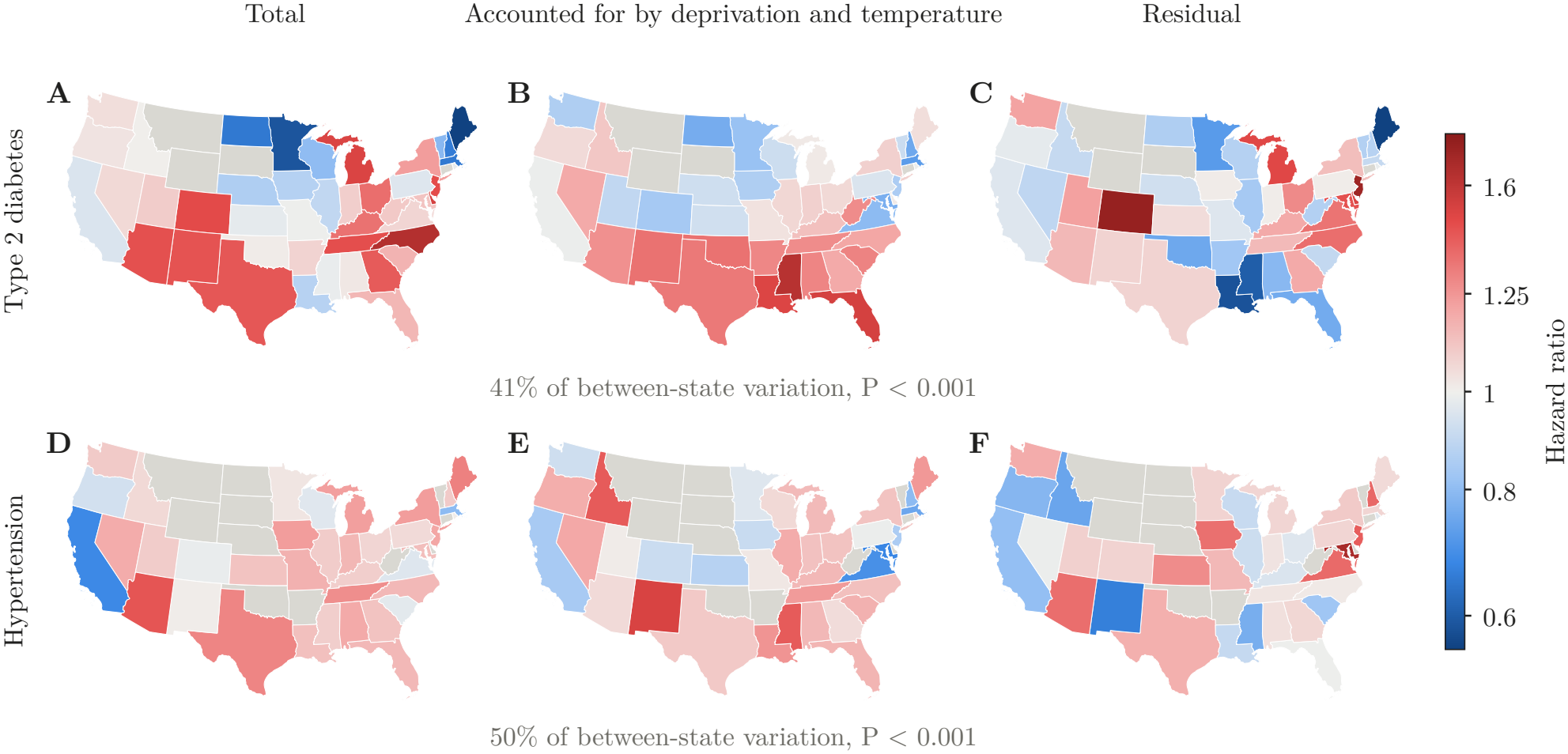
State differences in baseline risk. **A**, **D**, State effect of the main model, as a hazard ratio relative to the participant-weighted national average. **B**, **E**, Part accounted for by state means of area deprivation and temperature, from a participant-weighted regression of the state log hazard ratios on these two measures. **C**, **F**, The remainder. The share of between-state variation accounted for and its F-test P value are printed below each row. Top row, type 2 diabetes (44 states). Bottom row, hypertension (37 states). States with 20 or fewer participants are grey.

Baseline risk also varied among three-digit ZIP code areas (ZIP3s) within states (P *<* 0.001, Supplementary Note 3). State maps were nearly identical under independent, graph-based, conditional autoregressive and Gaussian-process priors, with correlations of 0.91 or higher.

### Both associations are the same across states and health systems

We next tested whether the associations of steps and RHR differed between locations. We compared states, and also EHR sites, because each health system has its own patients, coding and testing practices. These models used mean daily steps and mean daily RHR, with the main covariates, BMI and EHR-site strata. Per 1,000 mean daily steps, the HR was 0.94 (0.92, 0.97) for type 2 diabetes. This is weaker than the 0.904 of the main model, because a single slope for mean steps cannot give the least active days more weight. We used two complementary approaches.

First, we fitted a separate slope for each state with 10 or more events. Fig. 5A to D plot each state’s HR against the precision of its estimate. If all states shared one association, their estimates would scatter around the national line and stay inside the dashed limits, which narrow as precision grows. For both exposures and both outcomes, tests of equal slopes found no difference across states (P from 0.34 to 0.61) or across EHR sites (P from 0.20 to 0.76).

**Figure 5:**
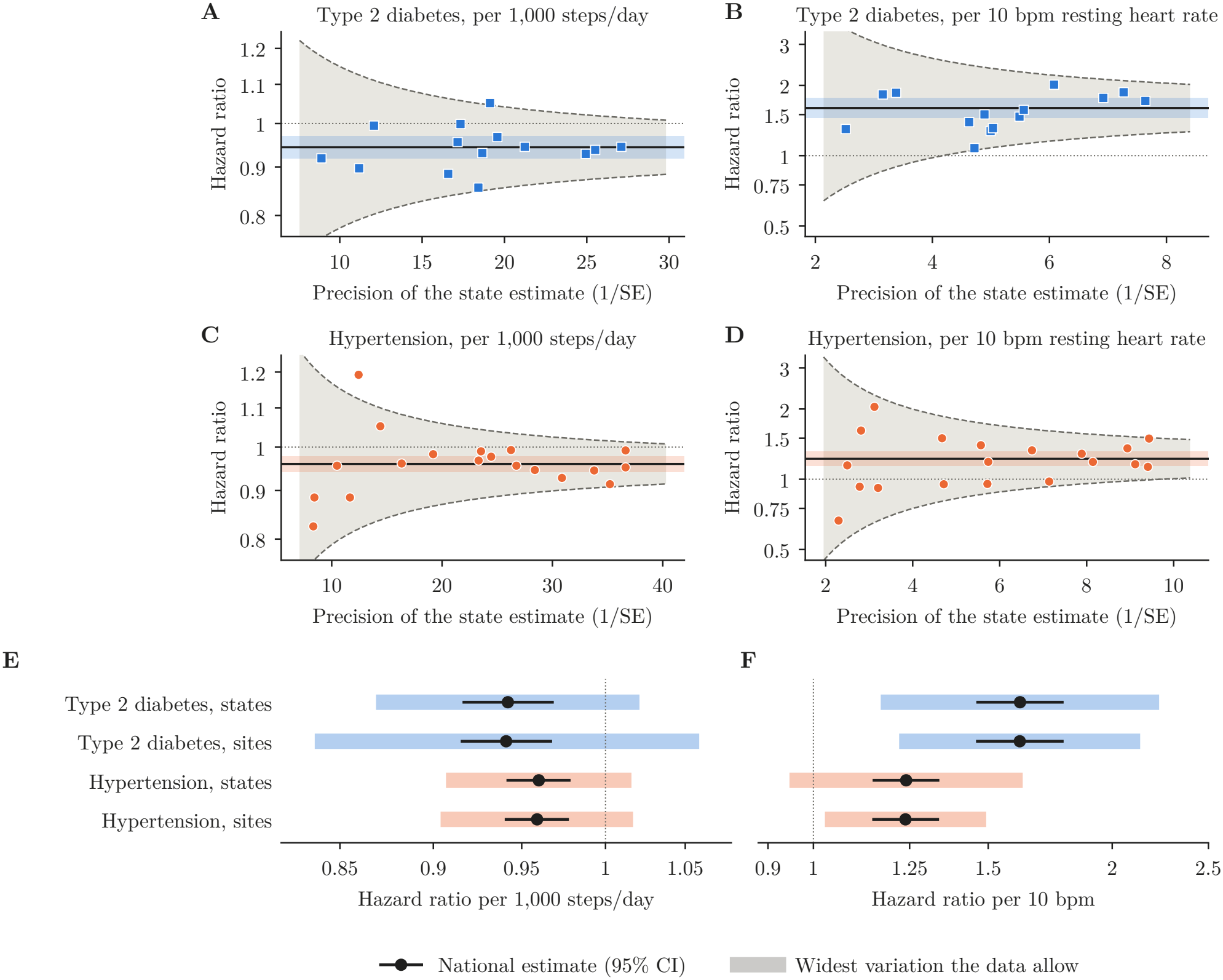
Transportability of the step and resting heart rate associations. **A**–**D**, Hazard ratio for each state with 10 or more events against the precision of its estimate (one over the standard error), per 1,000 steps/day (**A**, **C**) or per 10 beats per minute (bpm) of resting heart rate (**B**, **D**). The black line and coloured band show the common hazard ratio and its 95% confidence interval. The dashed lines are the 95% limits within which state estimates fall when all states share that hazard ratio. **E**, **F**, National hazard ratio (95% confidence interval) and the widest spread of location-specific hazard ratios that the data allow, for states and electronic health record sites. Each bar covers 95% of location-specific hazard ratios when the standard deviation of the random slope sits at its one-sided 95% upper confidence limit. Models include mean daily steps, mean daily resting heart rate, covariates and body mass index, stratified by electronic health record site.

A test that finds no difference does not show that differences are small. Second, we therefore added a random slope for each exposure and asked how much its association could vary between locations and still fit the data. The best estimate of this variation was zero in seven of the eight models and close to zero in the eighth. At its upper 95% confidence limit, 95% of state-specific HRs per 1,000 steps/day would lie between 0.87 and 1.02 for type 2 diabetes and between 0.91 and 1.02 for hypertension (Fig. 5E). For RHR, the corresponding ranges were 1.17 to 2.23 and 0.95 to 1.63 (Fig. 5F). Every state-specific HR for RHR and type 2 diabetes would therefore stay above 1. EHR sites gave similar ranges (Supplementary Table 6). For steps, neither the spread of a person’s days nor the weight of the tails against the middle varied by state or site (Supplementary Note 3).

### Daily heart rate per step

A cross-sectional *All of Us* study proposed daily heart rate per step (DHRPS), each day’s mean heart rate divided by that day’s steps, averaged over days ^23^. In our incident design, a higher DHRPS was associated with both outcomes. Per standard deviation (SD) of log DHRPS, the HR was 1.36 (95% CI (1.26, 1.48)) for type 2 diabetes and 1.23 (1.16, 1.30) for hypertension. Adjusted for mean heart rate and mean steps, as in the original study, the associations were weaker, with HRs of 1.16 (0.97, 1.39) and 1.19 (1.05, 1.34). The top DHRPS quartile, with the same adjustment, gave HRs of 1.27 (1.02, 1.58) and 1.14 (0.98, 1.34). These estimates changed little when the full step distribution replaced mean steps (Supplementary Fig. 3A).

DHRPS assumes that heart rate and steps matter only through their ratio. If so, a mean heart rate about 10% higher and about 10% fewer mean steps would carry the same risk. They did not. For type 2 diabetes, the HRs were 1.38 (1.29, 1.49) for the higher heart rate and 1.05 (1.04, 1.07) for the fewer steps (P for equality *<* 0.001). For hypertension, they were 1.14 (1.08, 1.21) and 1.04 (1.03, 1.06), with P = 0.001 (Supplementary Fig. 3B). Most of the DHRPS signal therefore came from heart rate.

### Sensitivity analyses

The step association was robust across the checks in Supplementary Notes 4 and 5. These checks varied the exposure definition, the quantile grid and weights, the valid-day rule, the outcome definition and the EHR-site stratification. They also added weather, day length, smoking, alcohol and testing intensity. In models without BMI and heart rate, all HRs for 1,000 additional steps on every day lay between 0.876 and 0.903 for diabetes and between 0.934 and 0.942 for hypertension. The full step distribution fitted slightly better than mean steps alone (difference in Akaike information criterion 4.2).

Heart rate depends on conditions and drugs that may also affect the risk of either outcome. The sleep estimates held after we adjusted for or excluded sleep apnoea, heart-rate-lowering drugs, cardiovascular disease and atrial fibrillation (Fig. 3C,D). Such conditions were common, with sleep apnoea in 16.1% of the diabetes risk set (Supplementary Table 17). The estimates also held after adding sleep duration and timing, and after excluding people with unusual sleep timing.

Early disease can lower activity and raise heart rate before diagnosis. The sleep estimates held after excluding people with raised glucose or blood pressure before the landmark (Fig. 3C,D). With the exposure lagged by 1 or 2 years, the step HR for diabetes stayed between 0.89 and 0.92, and the HR for RHR fell from 1.62 to 1.45 (Supplementary Table 10). With a 2-year lag, the HRs for sleep heart rate were 1.44 (1.27, 1.64) for diabetes and 1.15 (1.05, 1.26) for hypertension. The step associations met the proportional hazards assumption (P = 0.58 for diabetes and 0.21 for hypertension). The RHR association with diabetes was stronger in the first 2 years of follow-up (HR 1.91, CI (1.64, 2.23)) than later (1.47, CI (1.30, 1.65), P = 0.006, Supplementary Table 9).

We had declared eight primary contrasts before the final analysis. These were steps and RHR on every day, and sleep heart rate and the wake minus sleep difference, for each outcome. Seven of the eight remained significant after Holm correction, the exception being the wake minus sleep difference for diabetes.

## Discussion

In this national cohort, more daily steps and a lower RHR were associated with lower incidence of type 2 diabetes and hypertension. The least active days carried most of the step association for diabetes. Daily RHR was reached mostly during sleep, and heart rate during sleep carried its association with both outcomes. Baseline risk differed between states and followed state deprivation, whereas the associations of steps and RHR were the same across states and health systems.

Our step estimates agree with earlier *All of Us* analyses of average steps^9–11^. A year of data gives stronger associations than shorter windows ^12^. The distributional view adds that, within such a year, the least active days carry most of the association, so that raising the floor of a person’s week may matter more than adding to already active days. A recent *All of Us* study reported a strong cross-sectional association of the ratio of daily heart rate to steps with diabetes and hypertension ^23^. In our incident design, DHRPS also predicted both outcomes. However, the ratio added little beyond heart rate and steps entered separately, and heart rate carried most of its signal.

RHR reflects autonomic tone and predicts cardiovascular death^4^. In our study, the HRs per 10 bpm of RHR were 1.60 for diabetes and 1.21 for hypertension. These are larger than the meta-analytic estimates from cohorts that measured RHR once at baseline, 1.20 and 1.11^5,6^. A year of daily minima averages out day-to-day variation, which may reduce the dilution that a single measurement causes. Wearable RHR has several definitions^17,24,25^. The daily RHR we defined, the 5th percentile of each day’s minute heart rate, was reached mostly during sleep. On a typical day, three quarters of the minutes at or below it fell in the sleep window, and it lay 1 bpm above the 5th percentile of that day’s sleeping minutes. This daily RHR therefore behaves like a sleep measure that does not need a sleep log. That matters because 16% of the diabetes risk set had too few sleep-classified days.

The concentration of the signal in sleep agrees with the prognostic value of night-time heart rate^26^. During sleep, heart rate is free of activity and posture, so it reflects autonomic tone more directly. For hypertension, the days with the highest RHR carried the association, which may mark days of stress, poor recovery or illness. RHR is partly modifiable, because endurance training and yoga lower it^27^. Our results describe associations of physiological state, however, and trials would be needed to show that lowering RHR lowers risk.

The geographic results separate two questions that are often treated as one. Where people live shifted their baseline risk, and state deprivation accounted for much of this shift. Where people live did not change how strongly steps or RHR related to risk. For prevention, this pattern suggests that step targets can transfer across regions, whereas resources could follow deprivation. We kept deprivation and temperature out of the survival model to avoid spatial confounding. When an area covariate enters a model next to a spatial random effect, the two compete for the same between-area variation. This competition can bias the coefficient of the covariate and change the spatial effect ^28,29^. The two-step description instead treats the estimated state map as an outcome. Its shares are descriptive, because state deprivation and temperature are correlated with other state features. They describe places rather than the people who live there.

This study has several limitations. First, participants who share Fitbit data are older, more often female and more educated than the US population ^8^. This selection likely limits generalization more than it biases the internal comparisons. Still, state baseline risk in the cohort correlated with CDC state prevalence (r = 0.45 for diabetes and 0.49 for hypertension), so the sample captured the national geography of both conditions. Second, outcomes came from EHRs, so diagnosis depends on health-care contact. Adjustment for testing intensity did not change the step association (Supplementary Note 5). Third, reverse causation is possible, because early disease can reduce activity and raise heart rate before diagnosis. The RHR association with diabetes was stronger in the first 2 years after the landmark. It remained clear with a 2-year lag, so reverse causation is unlikely to explain it fully.

Fourth, with 690 diabetes events, the shape analyses had limited precision. Fifth, sleep and wake heart rate pooled all minutes of the year rather than nightly summaries, and wrist heart rate is less accurate during movement. Heart-rate variability is not available in this release. Finally, the design is observational, so we cannot exclude residual confounding.

In conclusion, the associations of daily steps and RHR with incident diabetes and hypertension were consistent across US states and health systems, whereas baseline risk followed state deprivation. Lifting a person’s least active days may be a useful target, and heart rate during sleep marks risk beyond steps. Trials and natural experiments in different regions could test whether the same step targets reduce risk everywhere.

## Methods

### Study population and ethics

The *All of Us* Research Program enrols adults in the United States and links survey, EHR, wearable and genomic data^7^. We used the Controlled Tier Dataset v9 (C2025Q4R6) in the Researcher Workbench. This research complies with all relevant ethical regulations. The program’s protocol and consent process were reviewed and approved by the *All of Us* Institutional Review Board, and all participants provided informed consent. Authorized users analyse only de-identified data under the program’s data passport model, so this secondary analysis did not need a separate review by an institutional review board. Data use followed the *All of Us* Data User Code of Conduct. We report the study according to the Strengthening the Reporting of Observational Studies in Epidemiology (STROBE) statement^30^. Following the program’s dissemination policy, we report no count between 1 and 20 and no statistic that would reveal such a count.

### Wearable data and landmark design

Participants contributed Fitbit data through one of two programmes. In the Fitbit Bring Your Own Device (BYOD) programme, launched in 2019, participants who already owned a Fitbit chose to share its data through the *All of Us* participant portal ^31^. In the Wearables Enhancing *All of Us* Research (WEAR) study, launched in 2021, the program gave a Fitbit Charge 4 or Versa 3 to invited participants who had already completed surveys and agreed to share their EHRs ^32^. The two programmes reach different people, and WEAR participants more often wore the device at night (Supplementary Table 15). We therefore adjusted for the programme. Daily steps were the sum of that day’s minute-level step counts. Minute heart rate was the mean of the readings between 30 and 220 bpm within that minute. A valid day had at least 600 minutes with heart-rate records and between 100 and 45,000 steps. The first valid day defined the baseline. The exposure year covered days 0 to 364 after baseline, and the landmark fell at day 365. The base cohort required linked EHRs, an EHR record after the landmark, at least 30 valid days in the exposure year and available three-digit ZIP code, sex and climate data. Follow-up for each outcome started at the landmark, so that no outcome event could influence the exposure.

### Exposures

For participant *i* with *n_i_* valid days, the step quantile function *Q_i_*(*p*) was the empirical quantile of the daily step totals across the person’s valid days, at levels *p* = 0.01, 0.02, …, 0.99. Quantiles between two ordered days were linearly interpolated, the default in most statistical software ^33^. In words, *Q_i_*(*p*) is the step count below which a fraction *p* of the person’s days fall. Daily RHR was the 5th percentile of that day’s minute-level heart rate, a daily minimum that is robust to single low readings. All participants in the base cohort had it on at least 30 days. Its quantile function across days with at least 600 heart-rate minutes, *R_i_*(*p*), was the second exposure, and its mean over days served as a simpler summary. We compared it with five other definitions in participants with sleep logs: the median and the 5th percentile of sleeping minutes, the median and the 5th percentile of waking minutes, and the all-day mean. Before fitting, we expressed daily steps in thousands and heart rate in units of 10 bpm, so each coefficient function is per 1,000 steps or per 10 bpm. The model is linear in the exposures, so these units only rescale the coefficients.

For the sleep analyses, we took the start and end time of each main sleep episode from the Fitbit sleep log. A heart-rate minute was categorized as sleeping if it fell inside an episode, including brief awakenings, and as waking otherwise. Waking minutes counted only on days with a sleep episode, one that ended that day or started that evening. Days without a sleep log therefore added no minutes to either group, and no clock time defined sleep. Participants needed at least 30 such days. Sleep heart rate was the median of all sleeping minutes in the exposure year, and wake heart rate was the median of all waking minutes. The primary sleep model used sleep heart rate and the wake minus sleep difference together, each per 10 bpm. A second version used the 5th percentiles in place of the medians. A functional version replaced sleep heart rate with the quantile function of sleeping-minute heart rate. To check when the daily minimum occurred, we counted on each sleep-classified day the minutes at or below that day’s RHR and the share of them that were sleeping. We averaged this share over the person’s days and compared it with the share of all the day’s minutes that were sleeping. We also computed the 5th percentiles of each day’s sleeping and waking minutes.

### Outcomes

Incident type 2 diabetes and incident hypertension were each analysed as a time-to-event in the Cox model, with time zero at the landmark. Type 2 diabetes followed an algorithm adapted from the eMERGE phenotype ^34^: a diabetes diagnosis with a diabetes medication or an abnormal glycaemic test, a medication with an abnormal test, a diagnosis with insulin, or diagnoses on two distinct dates. Incident hypertension was dated at the second hypertension diagnosis. For each outcome, we excluded participants with any evidence of the disease before the landmark from diagnoses, medications, or survey self-report. For hypertension, the medications included beta-blockers, which also lower heart rate. Follow-up ended at the event, the last EHR record or death, whichever came first, and participants who died without the event were censored.

### Covariates, clinical conditions and area data

We adjusted for age at the landmark, sex at birth, race, Hispanic ethnicity, device programme (BYOD or WEAR), income, education, employment and retirement, with an indicator for each missing value. Sex at birth, race and ethnicity came from the participant record. Race and ethnicity were self-identified and entered as markers of social and structural factors, not as biological variables. Sex at birth was a covariate, and we did not do sex-stratified analyses. Income, education and employment came from the program’s Basics survey, which participants complete at enrolment, using the most recent answer on record. BMI was the measurement closest to baseline, between 2 years before and 1 year after it, and entered as a quadratic term with a missing indicator. For the sensitivity analyses, we took from the EHR any record by the landmark of sleep apnoea or positive airway pressure therapy, atrial fibrillation, heart failure, ischaemic heart disease, cerebrovascular disease or thyroid disease. We also took heart-rate-lowering drugs (beta-blockers, verapamil, diltiazem, ivabradine and digoxin), glycated haemoglobin, fasting glucose and blood pressure recorded from the year before baseline to the landmark. Area deprivation was the *All of Us* deprivation index for three-digit ZIP code areas (ZIP3s) ^35^, and temperature was the mean monthly temperature over the exposure year from the National Oceanic and Atmospheric Administration climate-division dataset ^36^. We assigned each participant to a state by their ZIP3. Area measures were not in the survival model. They entered only the second-step description of the state map and the external checks.

### Spatially adjusted quantile-function Cox model

For participant *i* in state *s*(*i*) with EHR site *k*(*i*), the hazard at time *t* after the landmark was modelled as

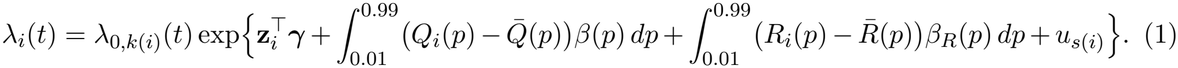

Here *λ*_0*,k*_ is the baseline hazard of EHR site *k*, and **z***_i_* holds the individual covariates and BMI. The coefficient function *β*(*p*) gives the log-hazard change per 1,000 additional steps at quantile level *p*, and *Q̄*(*p*) is the sample mean quantile function, which is the 2-Wasserstein barycentre of the participants’ step distributions. The coefficient function *β_R_*(*p*) captures the log-hazard change per 10 bpm increase of daily resting heart rate at quantile level *p* of the person’s days. The state effect *u_s_* captures differences in baseline risk between states.

The state effects followed the model of Besag, York and Mollié in its BYM2 parameterization ^37,38^,

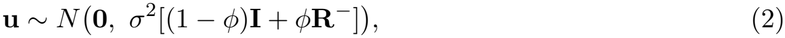

where **R**^−^ is the generalized inverse of the scaled intrinsic conditional autoregressive precision matrix on the shared-border graph of states. The spatial component has a sum-to-zero constraint. Because of the scaling, *σ*^2^ is approximately the total variance of **u**, and the mixing parameter *ϕ* is the share of that variance that is spatially smooth. Alaska and Hawaii were linked to their nearest states. We report the state variation as the median hazard ratio between two randomly chosen states.

We represented *β*(*p*) and *β_R_*(*p*) with seven cubic B-splines each and a second-difference penalty, and we approximated the integrals with Simpson weights on the quantile grid. Each smoothing parameter came from the Laplace-approximate marginal likelihood of a model with that exposure alone. We estimated the coefficients by maximizing the penalized partial likelihood with Breslow ties ^39,40^. The variance parameters (*σ, ϕ*) maximized the Laplace approximation to the marginal likelihood, with *ϕ* on a grid. Tests of *σ* = 0 and *ϕ* = 0 used an equal mixture of chi-squared distributions with 0 and 1 degree of freedom, since both nulls lie on the boundary^41^. Because *ϕ* is not identified when *σ* = 0, the test of *σ* = 0 is approximate. To test whether the shape of the RHR distribution added to its mean, we compared the main model with a model that used the mean in place of *R_i_*(*p*). The mean model is nested in the main model up to numerical integration. A constant *β_R_*(*p*) lies in the null space of the penalty and gives the person’s mean over days, apart from the trimming of the grid at 0.01 and 0.99. The likelihood-ratio test used the difference in effective degrees of freedom, so its P-value should be considered approximate. A change Δ(*p*) to a person’s quantile function changes the log hazard by *∫^0.99^_0.01_ Δ(p)β(p)dp*. The contrast “1,000 additional steps on every day” uses Δ(*p*) = 1. The contrast “1,000 additional steps on the least active 20% of days” uses Δ(*p*) = 1 for *p ≤* 0.2 and 0 otherwise. The sleep models used the same Cox model, with the step quantile function, covariates, BMI and EHR-site strata, and with the sleep exposures in place of *R_i_*(*p*). They did not include the state effect, because removing it from the main model left the exposure estimates essentially unchanged.

### Second step: state differences in baseline risk

Area covariates entered next to a spatial random effect compete with it for the same variation and can bias the covariate estimates, a problem known as spatial confounding^28,29^. We therefore kept them out of the survival model and described the estimated state map in a second step. For each outcome, we regressed the state log HRs *û_s_*, centred at their participant-weighted mean, on the state means of the deprivation index and of exposure-year temperature. The regression used the states with more than 20 participants, weighted by the number of participants, because a state’s estimate is more precise when it has more participants. We report the coefficient of determination *R*^2^, the share of between-state variation accounted for, with its F test, for both measures together and for each alone. Unweighted fits and the map without EHR-site strata served as sensitivity analyses. The fitted values and residuals form the maps in Fig. 4B,C,E,F. These shares describe the map and carry no causal meaning.

### Heterogeneity of the associations

We tested whether the associations of mean daily steps and mean daily RHR with each outcome varied by state or EHR site. Each model included both exposures, the main covariates, BMI and EHR-site strata. For each exposure and unit, we added a random intercept and a random slope for that unit, with the exposure centred within units, so that a slope could not imitate an intercept. We computed the profile likelihood of the slope SD, its one-sided 95% upper bound (likelihood-ratio drop of 2.71), and the range of unit-specific HRs implied by that bound. A variance-component score test^42^ gave a second check. We also fitted separate slopes for units with 10 or more events and tested their equality. In the funnel plots, the 95% limits are the common estimate plus or minus 1.96 standard errors at each level of precision. For steps and type 2 diabetes, the same analyses also covered three-digit ZIP code areas and two shape scores of the quantile function, its spread and its tails against the middle, each made orthogonal to the mean.

### Proportional hazards, lags and multiple testing

To check proportional hazards, we split follow-up at 2 years and fitted a Cox model with delayed entry, mean daily steps, mean RHR and their interactions with the later period. A Wald test of each interaction compared the HRs before and after 2 years. For lagged analyses, we dropped the first 1 or 2 years of follow-up and the people with events or censoring in that time. Before the final analysis, we declared eight primary contrasts and corrected them with the Holm procedure. All other contrasts received Benjamini and Hochberg q values within their model family. All P values are two-sided, except the tests of variance components on the boundary and the one-sided upper confidence bound of the slope SD.

### Sensitivity analyses and software

Supplementary Notes 3 to 6 describe the sensitivity analyses. The spatial checks covered alternative priors and ZIP3 models. The exposure checks covered monthly quantile functions, grids and weights, valid-day rules and the comparison of the mean with the full distribution. Further checks covered outcome definitions, detection, weather, smoking, alcohol and heart rate per step. The sleep checks added sleep duration, efficiency and timing, adjusted for or excluded the clinical conditions, excluded raised glycated haemoglobin, fasting glucose or blood pressure, and excluded sleep midpoints outside 00:00 to 08:00. For DHRPS, we divided each valid day’s mean heart rate by that day’s steps (per 1,000) and averaged over the person’s valid days, as in the original study ^23^. We entered it per SD of its logarithm, alone and adjusted for mean heart rate and mean steps, and as a top-quartile indicator adjusted for mean heart rate and mean steps. A Wald test compared the coefficients of log mean heart rate and log mean steps, which are equal and opposite when a ratio of heart rate to steps is the right summary. These models adjusted for the main covariates and BMI, with EHR-site strata.

We wrote the models in Python 3.12.13 (NumPy 2.4.3, SciPy 1.17.1 and pandas 2.3.3) and checked them against simulated data with known effects. We used a large language model (Claude, Anthropic) to help draft code and edit text. The authors checked all code, results and text.

## Data Availability

This study used data from the All of Us Research Program's Controlled Tier Dataset v9 (C2025Q4R6), available to authorized users on the Researcher Workbench (https://workbench.researchallofus.org/). Access requires an institutional Data Use and Registration Agreement, identity verification, the program's research ethics training and, for the Controlled Tier, further training. Individual-level data cannot be shared outside the Researcher Workbench under the program's data use policies. Aggregate results are reported in the manuscript and the Supplementary Information.

## Code availability

The model code, the analysis notebooks with all outputs cleared and the figure scripts are available from the corresponding author on request. On publication, they will be released on GitHub and archived on Zenodo with a DOI. The notebooks run only inside the *All of Us* Researcher Workbench, where approved Controlled Tier researchers can reproduce the analysis.

## Acknowledgements

We gratefully acknowledge *All of Us* participants for their contributions, without whom this research would not have been possible. We also thank the National Institutes of Health’s *All of Us* Research Program for making available the participant data examined in this study. D.D. was supported by a start-up grant from Texas A&M University.

## Author contributions

D.D. conceived the study, analysed the data and wrote the draft. R.G. and I.S. contributed to the methods and revised the manuscript.

