## Supplementary Information for "Daily step and resting heart-rate distributions are consistent markers of geographically varying diabetes and hypertension risk"


**Contents.** Supplementary Note 1, cohort and outcomes. Supplementary Note 2, model fitting. Supplementary Note 3, spatial analyses and transportability. Supplementary Note 4, exposure definition, model form and BMI. Supplementary Note 5, confounding, detection and lag. Supplementary Note 6, resting, sleep and wake heart rate. Supplementary Figs. 1 to 3. Supplementary Tables 1 to 18.

All estimates are hazard ratios (HRs) with 95% confidence intervals (CIs) from Cox models with baseline hazards stratified by electronic health record (EHR) site, unless stated otherwise. The main covariates were age, sex at birth, race, Hispanic ethnicity, device programme, income, education, employment and retirement. Checks that predate the final model also adjusted for area temperature and omit body mass index (BMI) and heart rate. Each table states its adjustment set. Area measures do not enter the main survival model. They describe the estimated state map in a second step (Supplementary Note 3).

#### Supplementary Note 1. Cohort and outcomes

##### Valid days and landmark

Wear came from the minute heart-rate table. A valid day had at least 600 distinct minutes with heart-rate records and between 100 and 45,000 steps. Daily steps were the sum of minute steps. The first valid day defined the baseline, the exposure year covered days 0 to 364, and the landmark fell at day 365. Participants needed at least 30 valid days in the exposure year.

##### Follow-up

Participants needed linked EHR data. Follow-up ended at the event, at death or at the last EHR record. EHR records came from health-system sites and from participant-mediated EHR, the same sources used to find cases. EHR data in this release end on 1 January 2025. Participants without EHR follow-up after the landmark were excluded.

##### Type 2 diabetes

We used an eMERGE-type algorithm[1]. A participant became a case when any of five combinations first occurred: a diagnosis with a diabetes medication, a diagnosis with an abnormal test, a medication with an abnormal test, a diagnosis with insulin, or diagnoses on two dates. Abnormal tests were an HbA1c of 6.5% or higher, a fasting glucose of 126 mg/dL or higher, or a random glucose of

200 mg/dL or higher. We excluded participants with any diabetes evidence before the landmark, including self-reported type 2 diabetes on a survey completed by the landmark.

#### Hypertension

The primary event was the second hypertension diagnosis. We excluded participants with prior diagnoses, antihypertensive medications including beta-blockers, or self-reported hypertension. Supplementary Table 1 compares four definitions. The step association changed little across them, with HRs from 0.934 to 0.942 for 1,000 more steps on every day.

#### EHR-site strata

Each participant was assigned to the EHR source with the most visits. Participant-mediated sources formed their own strata, and sites with fewer than 300 participants were pooled, which gave 24 strata. Most three-digit ZIP code areas (ZIP3s) draw their participants from one site, so the strata separate health-system differences from geography.

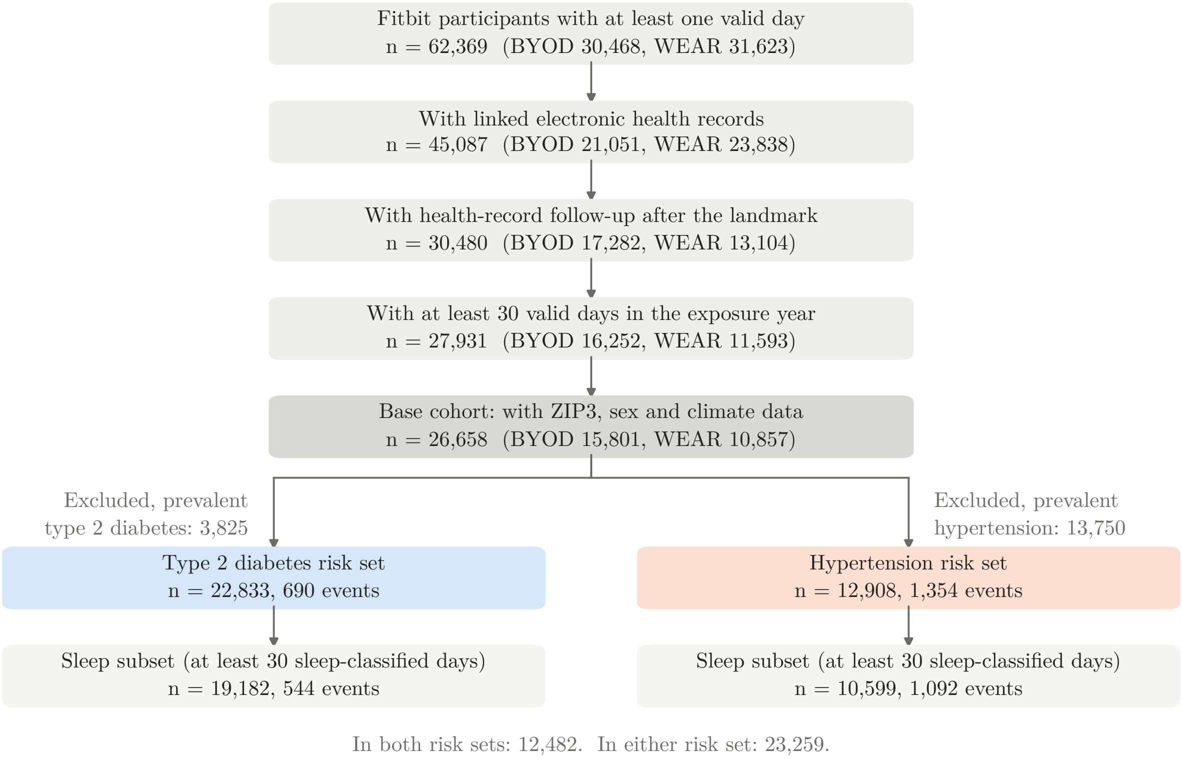


**Supplementary Fig. 1: Participant flow.** Steps shared by both outcomes define the base cohort. All participants in the base cohort had daily resting heart rate on at least 30 days. Each risk set then excludes participants with the disease before or during the exposure year, and for type 2 diabetes also self-reported diabetes by the landmark. The sleep subsets, with at least 30 sleep-classified days, are the samples of the sleep and wake analyses. BYOD, participants who brought their own Fitbit. WEAR, the program's study in which participants received a Fitbit device.

**Supplementary Table 1: Incident hypertension under four definitions.** Hazard ratios (95% CI) for 1,000 more steps/day.

| Definition | Participants | Events | Person-years | Every day | Least active 20% | Most active 20% |
| --- | --- | --- | --- | --- | --- | --- |
| Second diagnosis (primary) | 12,908 | 1,354 | 46,369 | 0.941 (0.916, 0.967) | 0.987 (0.951, 1.024) | 0.982 (0.961, 1.003) |
| First diagnosis | 12,908 | 1,813 | 44,889 | 0.940 (0.917, 0.964) | 0.981 (0.942, 1.022) | 0.978 (0.957, 1.000) |
| Second diagnosis, prevalence also from two high readings | 10,126 | 1,016 | 38,840 | 0.934 (0.904, 0.965) | 0.978 (0.929, 1.030) | 0.978 (0.951, 1.006) |
| Second diagnosis, prevalence from diagnoses only | 16,839 | 1,795 | 55,694 | 0.942 (0.920, 0.964) | 0.983 (0.951, 1.016) | 0.985 (0.966, 1.005) |

Prevalence evidence before the landmark: diagnoses, antihypertensive medications including beta-blockers, and survey self-report, unless stated otherwise. Models adjust for the main covariates with EHR-site strata, without BMI and heart rate.

### Supplementary Note 2. Model fitting

#### Coefficient functions

Each coefficient function used seven cubic B-splines on the quantile levels 0.01 to 0.99, with a second-difference penalty[2]. Integrals over the quantile level used Simpson weights on the grid. The smoothing parameter of each function maximized the Laplace-approximate marginal likelihood of a model with that exposure, the covariates and EHR-site strata[3]. We then held it fixed in the larger models. Confidence intervals for contrasts came from the inverse of the penalized information matrix.

#### Contrasts

A change $\Delta(p)$ in a person’s quantile function changes the log hazard by $\int \Delta(p)\beta(p)\,dp$. “Every day” sets $\Delta(p) = 1$. “Least active 20% of days” sets $\Delta(p) = 1$ for $p \leq 0.2$ and 0 otherwise, and “most active 20%” does the same for $p \geq 0.8$. The resting heart-rate contrasts use 10 bpm in place of 1,000 steps.

#### State effects

The state effects followed the BYM2 model[4] on the shared-border graph of states, with Alaska and Hawaii linked to their nearest states. For each mixing value $\phi$ in $\{0, 0.25, 0.5, 0.75, 0.99\}$, we maximized the Laplace approximation to the marginal likelihood over the SD $\sigma$ on the log scale. The pair with the highest approximation was retained. Tests of $\sigma = 0$ and $\phi = 0$ used an equal mixture of chi-squared distributions with 0 and 1 degree of freedom[5]. Because $\phi$ is not identified when $\sigma = 0$, the test of $\sigma = 0$ is approximate. The median HR between two randomly chosen states was $\exp\{\sqrt{2}\,\sigma\,\Phi^{-1}(0.75)\}$.

#### Maps

The total map is the state effect of the main model, which has no area covariates. Each map was centred at its participant-weighted mean. The accounted-for and residual maps come from the second step in Supplementary Note 3. Supplementary Table 2 shows that the state effect and the form of resting heart rate left the exposure estimates unchanged.

**Supplementary Table 2: Step and resting heart-rate estimates across the model sequence.**

| Model | Steps, every day | Steps, least active 20% | Resting HR, every day | MHR | P, state |
|---|---|---|---|---|---|
| *Type 2 diabetes* | | | | | |
| National, mean resting HR | 0.899 (0.860, 0.941) | 0.898 (0.837, 0.963) | 1.626 (1.474, 1.794) | n/a | n/a |
| State effect, mean resting HR | 0.900 (0.860, 0.942) | 0.898 (0.837, 0.963) | 1.626 (1.473, 1.795) | 1.51 | 0.001 |
| Main model: state effect, resting HR distribution | 0.904 (0.864, 0.946) | 0.905 (0.844, 0.971) | 1.598 (1.433, 1.781) | 1.51 | 0.001 |
| *Hypertension* | | | | | |
| National, mean resting HR | 0.952 (0.926, 0.979) | 0.973 (0.935, 1.014) | 1.257 (1.167, 1.354) | n/a | n/a |
| State effect, mean resting HR | 0.954 (0.928, 0.981) | 0.975 (0.937, 1.016) | 1.240 (1.151, 1.336) | 1.24 | $<0.001$ |
| Main model: state effect, resting HR distribution | 0.959 (0.933, 0.987) | 0.983 (0.943, 1.023) | 1.210 (1.115, 1.314) | 1.24 | $<0.001$ |

Hazard ratios (95% CI). Steps per 1,000/day, resting heart rate per 10 bpm. MHR, median hazard ratio between two randomly chosen states. P, state, likelihood-ratio test of a state effect against an equal mixture of $\chi^2_0$ and $\chi^2_1$. In the main model, the state effect was estimated with mean resting heart rate and held fixed. All models include BMI and EHR-site strata and no area covariates.

### Supplementary Note 3. Spatial analyses and transportability

#### Choice of the state effect

We compared independent state effects with three graph-based priors, a Leroux conditional autoregressive prior and a Gaussian process on distance (Supplementary Table 3). All improved on a model without state effects by 6.5 to 8.2 log-likelihood units, against 6.8 for independent effects. The data therefore did not favour spatial smoothing. The state maps from the seven priors correlated at 0.91 or higher. We used BYM2 on shared borders because it contains independent effects as a special case and estimates the smooth share $\phi$.

**Supplementary Table 3: State effect under alternative priors.**

| Prior | $\rho$, $\phi$ or range | Gain | Map SD | Median HR | HR per 1,000 steps/day |
|---|---|---|---|---|---|
| None | | 0.00 | 0.00 | 1.00 | 0.904 (0.880, 0.928) |
| Independent | | 6.79 | 0.28 | 1.31 | 0.905 (0.881, 0.929) |
| ICAR, 4 nearest states | | 7.13 | 0.30 | 1.34 | 0.905 (0.881, 0.929) |
| ICAR, shared borders | | 6.55 | 0.30 | 1.32 | 0.905 (0.881, 0.929) |
| Leroux CAR, shared borders | 0.75 | 7.20 | 0.29 | 1.32 | 0.905 (0.881, 0.929) |
| BYM2, shared borders (main) | 0.50 | 6.83 | 0.29 | 1.32 | 0.905 (0.881, 0.929) |
| BYM2, 4 nearest states | 0.99 | 7.11 | 0.30 | 1.33 | 0.905 (0.881, 0.929) |
| Gaussian process on distance | 300 km | 8.16 | 0.30 | 1.33 | 0.905 (0.881, 0.929) |

Models with mean daily steps, the main covariates without temperature, BMI and heart rate, and EHR-site strata. Gain, Laplace-approximate log marginal likelihood minus that of the model without a state effect. Map SD, SD of the estimated state effects on the log-hazard scale.

#### States and ZIP3 areas

With the step quantile function, the main covariates and EHR-site strata, ZIP3 random intercepts had an SD of 0.33 on the log-hazard scale ($P < 0.001$). State intercepts had an SD of 0.32 ($P = 0.010$). Fitted together, ZIP3 effects remained beyond states (SD 0.30, $P = 0.003$), and state effects remained beyond ZIP3 areas (SD 0.30, $P = 0.034$). We mapped states because ZIP3 effects mix geography with the single health system that serves most ZIP3s.

#### Second step: deprivation and temperature

Area covariates entered next to a spatial effect compete with it for the same variation and can bias their own estimates and the estimated map. We therefore kept them out of the survival model and regressed the estimated state log hazard ratios on state means of deprivation and temperature (Supplementary Table 4). Among states with more than 20 participants and weighted by participants, the two measures together accounted for 41% of the between-state variation in type 2 diabetes risk and 50% in hypertension risk. Deprivation carried most of it. For hypertension, temperature added to deprivation only when both entered together, with higher risk in colder states. Without weights, small states with uncertain estimates count as much as large ones, and the shares fell to 22% and 10%. The map without EHR-site strata gave similar weighted shares (47% and 46%). The estimated smooth share of the state variance was 0.75 for diabetes, which did not differ from zero ($P = 0.42$), and zero for hypertension.

#### External consistency

Supplementary Fig. 2 and Supplementary Table 5 compare the state HRs with state prevalence estimates from the Centers for Disease Control and Prevention (CDC) PLACES project. State HRs of the unstratified total map correlated with age-adjusted prevalence of diabetes ($r = 0.45$) and of high blood pressure ($r = 0.49$). Deprivation remained correlated after weighting by participants and among larger states. Under weighting, the temperature correlation fell to 0.30 for diabetes and to about zero for hypertension. The site-stratified map gave weaker correlations, as expected when strata absorb differences between health systems.

#### Transportability

For both exposures and both outcomes, the random slope had an estimated SD of zero, or close to zero, for states and for EHR sites (Supplementary Table 6). At the upper bounds, 95% of state HRs per 1,000 steps/day would lie between 0.87 and 1.02 for type 2 diabetes and between 0.91 and 1.02 for hypertension. For RHR per 10 bpm, the ranges were 1.17 to 2.23 and 0.95 to 1.63. Separate slopes for states and sites with 10 or more events did not differ, with P from 0.20 to 0.76. The spread of a person's days and their tails against the middle showed no variation by state or site.

**Supplementary Table 4: Second step: state baseline hazard ratios against state deprivation and temperature.**

| Map, weighting and state measures | States | Share | F test | HR per SD, deprivation | HR per SD, temperature |
|---|---|---|---|---|---|
| *Type 2 diabetes* | | | | | |
| Site-stratified, weighted: Deprivation and temperature | 44 | 41% | $F_{2,41} = 14.42$, P <0.001 | 1.18 (1.08, 1.28) | 1.03 (0.95, 1.11) |
| Site-stratified, weighted: Deprivation | 44 | 41% | $F_{1,42} = 28.86$, P <0.001 | 1.20 (1.12, 1.28) | |
| Site-stratified, weighted: Temperature | 44 | 19% | $F_{1,42} = 10.07$, P = 0.003 | | 1.13 (1.05, 1.22) |
| Site-stratified, unweighted: Deprivation and temperature | 44 | 22% | $F_{2,41} = 5.92$, P = 0.005 | 1.03 (0.95, 1.12) | 1.11 (1.00, 1.23) |
| Site-stratified, unweighted: Deprivation | 44 | 15% | $F_{1,42} = 7.19$, P = 0.010 | 1.09 (1.02, 1.17) | |
| Site-stratified, unweighted: Temperature | 44 | 22% | $F_{1,42} = 11.49$, P = 0.002 | | 1.14 (1.06, 1.23) |
| Unstratified, weighted: Deprivation and temperature | 44 | 47% | $F_{2,41} = 18.50$, P <0.001 | 1.19 (1.12, 1.27) | 0.96 (0.91, 1.03) |
| Unstratified, weighted: Deprivation | 44 | 46% | $F_{1,42} = 35.52$, P <0.001 | 1.17 (1.11, 1.23) | |
| Unstratified, weighted: Temperature | 44 | 9% | $F_{1,42} = 4.16$, P = 0.048 | | 1.07 (1.00, 1.14) |
| Unstratified, unweighted: Deprivation and temperature | 44 | 19% | $F_{2,41} = 4.88$, P = 0.013 | 1.03 (0.97, 1.10) | 1.06 (0.98, 1.14) |
| Unstratified, unweighted: Deprivation | 44 | 15% | $F_{1,42} = 7.32$, P = 0.010 | 1.07 (1.02, 1.12) | |
| Unstratified, unweighted: Temperature | 44 | 17% | $F_{1,42} = 8.67$, P = 0.005 | | 1.09 (1.03, 1.15) |
| *Hypertension* | | | | | |
| Site-stratified, weighted: Deprivation and temperature | 37 | 50% | $F_{2,34} = 16.96$, P <0.001 | 1.22 (1.14, 1.31) | 0.88 (0.82, 0.94) |
| Site-stratified, weighted: Deprivation | 37 | 28% | $F_{1,35} = 13.86$, P <0.001 | 1.13 (1.06, 1.20) | |
| Site-stratified, weighted: Temperature | 37 | 0% | $F_{1,35} = 0.08$, P = 0.779 | | 0.99 (0.92, 1.07) |
| Site-stratified, unweighted: Deprivation and temperature | 37 | 10% | $F_{2,34} = 1.87$, P = 0.169 | 1.04 (0.99, 1.09) | 0.99 (0.93, 1.05) |
| Site-stratified, unweighted: Deprivation | 37 | 10% | $F_{1,35} = 3.78$, P = 0.060 | 1.04 (1.00, 1.07) | |
| Site-stratified, unweighted: Temperature | 37 | 3% | $F_{1,35} = 1.07$, P = 0.309 | | 1.03 (0.98, 1.07) |
| Unstratified, weighted: Deprivation and temperature | 37 | 46% | $F_{2,34} = 14.75$, P <0.001 | 1.24 (1.15, 1.34) | 0.88 (0.81, 0.95) |
| Unstratified, weighted: Deprivation | 37 | 30% | $F_{1,35} = 14.87$, P <0.001 | 1.15 (1.07, 1.23) | |
| Unstratified, weighted: Temperature | 37 | 0% | $F_{1,35} = 0.00$, P = 0.975 | | 1.00 (0.92, 1.09) |
| Unstratified, unweighted: Deprivation and temperature | 37 | 14% | $F_{2,34} = 2.73$, P = 0.080 | 1.03 (0.98, 1.10) | 1.03 (0.96, 1.11) |
| Unstratified, unweighted: Deprivation | 37 | 12% | $F_{1,35} = 4.88$, P = 0.034 | 1.05 (1.01, 1.10) | |
| Unstratified, unweighted: Temperature | 37 | 10% | $F_{1,35} = 4.11$, P = 0.050 | | 1.06 (1.00, 1.12) |

Regression of the state log hazard ratios of the main model (site-stratified) or of the same model without EHR-site strata (unstratified) on state means of the deprivation index and of exposure-year temperature, among states with more than 20 participants. Share, $R^2$, the share of between-state variation accounted for. Weighted, by the number of participants. HR per SD, hazard ratio per participant-weighted SD of the state mean. The fitted values and residuals of the first row of each outcome give Fig. 4B,C,E,F of the main text.

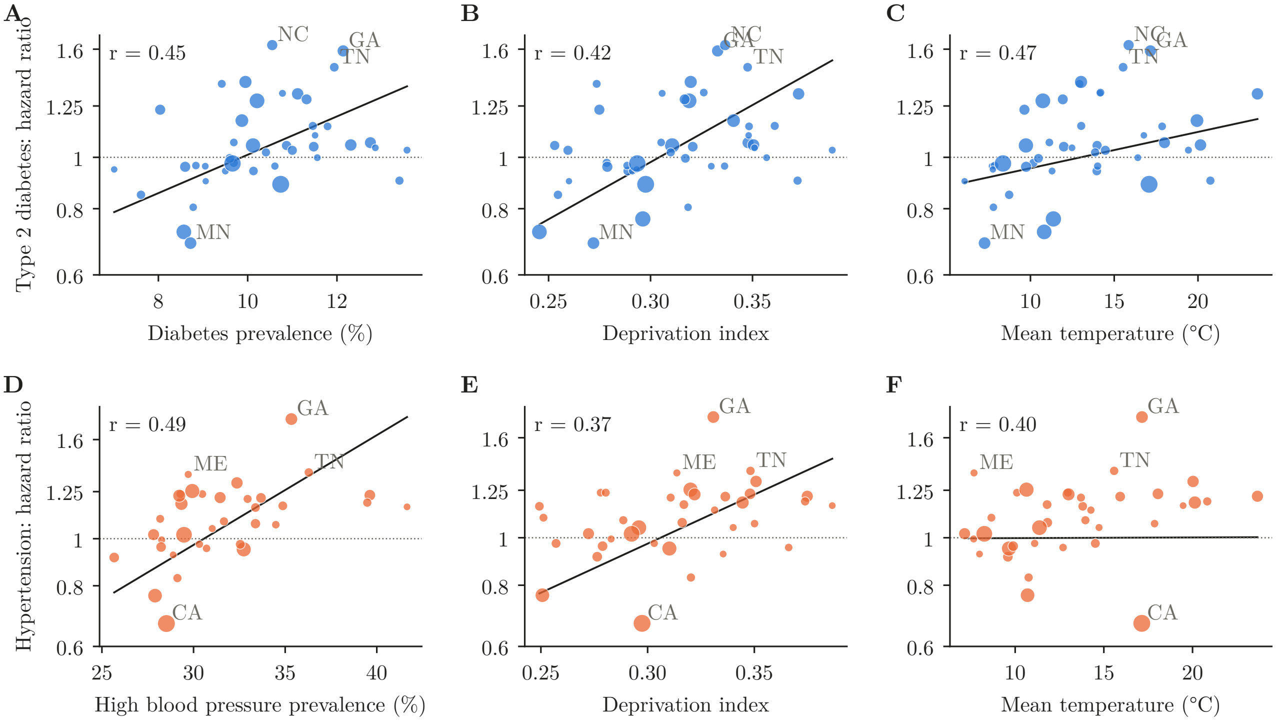


**Supplementary Fig. 2: State baseline hazard ratios against external state measures.** Rows, type 2 diabetes (**A** to **C**) and hypertension (**D** to **F**). Columns, CDC age-adjusted prevalence of the matching condition, mean area deprivation index and mean exposure-year temperature. Points are states with more than 20 participants, sized by participants, from the model without EHR-site strata. Lines are participant-weighted fits. r, Spearman correlation.

**Supplementary Table 5: Correlation of state baseline hazard ratios with external state measures.**

| | Unstratified map | | | Site-stratified map | | |
|---|---|---|---|---|---|---|
| State measure | Spearman r (P) | Weighted r | r, larger | Spearman r (P) | Weighted r | r, larger |
| *Type 2 diabetes* | | | | | | |
| Diabetes prevalence, age-adjusted | 0.45 (0.003) | 0.44 | 0.42 | 0.38 (0.01) | 0.48 | 0.33 |
| Diabetes prevalence, crude | 0.47 (0.002) | 0.49 | 0.47 | 0.37 (0.01) | 0.45 | 0.33 |
| High blood pressure prevalence, age-adjusted | 0.41 (0.007) | 0.45 | 0.43 | 0.32 (0.04) | 0.47 | 0.34 |
| High blood pressure prevalence, crude | 0.40 (0.010) | 0.44 | 0.38 | 0.28 (0.07) | 0.40 | 0.26 |
| Mean deprivation index | 0.42 (0.004) | 0.68 | 0.58 | 0.35 (0.02) | 0.64 | 0.47 |
| Mean temperature | 0.47 (0.002) | 0.30 | 0.40 | 0.44 (0.003) | 0.44 | 0.35 |
| *Hypertension* | | | | | | |
| Diabetes prevalence, age-adjusted | 0.40 (0.02) | 0.29 | 0.61 | 0.18 (0.31) | 0.12 | 0.36 |
| Diabetes prevalence, crude | 0.41 (0.01) | 0.40 | 0.57 | 0.19 (0.28) | 0.27 | 0.34 |
| High blood pressure prevalence, age-adjusted | 0.49 (0.003) | 0.56 | 0.55 | 0.32 (0.06) | 0.50 | 0.41 |
| High blood pressure prevalence, crude | 0.48 (0.003) | 0.59 | 0.52 | 0.30 (0.08) | 0.58 | 0.39 |
| Mean deprivation index | 0.37 (0.03) | 0.55 | 0.75 | 0.27 (0.11) | 0.53 | 0.71 |
| Mean temperature | 0.40 (0.01) | 0.01 | 0.55 | 0.24 (0.15) | -0.05 | 0.46 |

Prevalence from CDC PLACES county estimates, weighted by county population to states. States with more than 20 participants: 42 (prevalence) or 44 (area measures) for type 2 diabetes, 35 or 37 for hypertension. Weighted r, Pearson correlation weighted by participants. r, larger, Spearman r among states with 100 or more participants. Unstratified, total state effects from a model without EHR-site strata. Site-stratified, total state effects of the main model sequence (Supplementary Table 2).

**Supplementary Table 6: Transportability of the step and resting heart rate associations.**

| Exposure | Unit | National HR (95% CI) | Upper bound | Unit HRs at the bound | Score P | Equal slopes |
|---|---|---|---|---|---|---|
| *Type 2 diabetes* | | | | | | |
| Mean daily steps (per 1,000/day) | State | 0.942 (0.917, 0.968) | 0.041 | 0.869 to 1.021 | 0.70 | $\chi^2_{13} = 11.00$, P = 0.61 |
| Mean daily steps (per 1,000/day) | EHR site | 0.941 (0.916, 0.967) | 0.060 | 0.837 to 1.059 | 0.46 | $\chi^2_{21} = 26.21$, P = 0.20 |
| Mean daily RHR (per 10 bpm) | State | 1.615 (1.464, 1.781) | 0.165 | 1.169 to 2.230 | 0.55 | $\chi^2_{13} = 11.35$, P = 0.58 |
| Mean daily RHR (per 10 bpm) | EHR site | 1.614 (1.463, 1.781) | 0.143 | 1.220 to 2.134 | 0.72 | $\chi^2_{21} = 18.04$, P = 0.65 |
| *Hypertension* | | | | | | |
| Mean daily steps (per 1,000/day) | State | 0.960 (0.942, 0.978) | 0.029 | 0.907 to 1.016 | 0.58 | $\chi^2_{18} = 19.83$, P = 0.34 |
| Mean daily steps (per 1,000/day) | EHR site | 0.959 (0.941, 0.977) | 0.030 | 0.904 to 1.017 | 0.59 | $\chi^2_{29} = 23.42$, P = 0.76 |
| Mean daily RHR (per 10 bpm) | State | 1.240 (1.151, 1.335) | 0.138 | 0.946 to 1.625 | 0.39 | $\chi^2_{18} = 19.92$, P = 0.34 |
| Mean daily RHR (per 10 bpm) | EHR site | 1.238 (1.150, 1.334) | 0.095 | 1.027 to 1.493 | 0.85 | $\chi^2_{29} = 25.23$, P = 0.67 |
| *Shape of the step distribution, type 2 diabetes (earlier models)* | | | | | | |
| Spread of days (per SD) | State | 1.028 (0.943, 1.120) | 0.143 | 0.777 to 1.361 | 0.56 | |
| Spread of days (per SD) | EHR site | 1.027 (0.942, 1.119) | 0.192 | 0.705 to 1.496 | 0.49 | |
| Tails against middle (per SD) | State | 0.894 (0.826, 0.968) | 0.135 | 0.687 to 1.165 | 0.46 | |
| Tails against middle (per SD) | EHR site | 0.899 (0.831, 0.972) | 0.113 | 0.720 to 1.122 | 0.81 | |
| Mean daily steps (per 1,000/day) | ZIP3 | 0.906 (0.882, 0.930) | 0.063 | 0.801 to 1.024 | 0.49 | |

Upper bound, one-sided 95% bound for the standard deviation (SD) of the random slope, from the profile likelihood. Unit HRs at the bound, central 95% range of unit-specific hazard ratios if the SD were at its upper bound. Score P, variance-component score test of SD = 0. Equal slopes, Wald test that the separate slopes of all units with 10 or more events are equal. Top rows: one model per outcome with mean daily steps, mean daily resting heart rate (RHR), the main covariates and BMI, with EHR-site strata and a random intercept for the same unit. Bottom rows: earlier models with the main covariates only. Spread and tails scores are orthogonal to the mean.

### Supplementary Note 4. Exposure definition, model form and BMI

#### Exposure definition

The step association hardly changed with the quantile grid, the integration weights, the valid-day rule, month-balanced weighting or the EHR-site strata (Supplementary Table 7). HRs for 1,000 more steps on every day lay between 0.882 and 0.887. Monthly quantile functions, the exposure of our earlier draft, gave 0.903 (0.865, 0.943).

**Supplementary Table 7: Step associations with type 2 diabetes under alternative exposure definitions and strata.**

| Definition | Participants | Events | Every day | Least active 20% | Most active 20% |
| --- | --- | --- | --- | --- | --- |
| Primary: annual, levels 0.01 to 0.99, Simpson weights, 30 or more valid days | 22,833 | 690 | 0.882 (0.841, 0.926) | 0.920 (0.842, 1.005) | 0.958 (0.914, 1.005) |
| Trapezoid weights | 22,833 | 690 | 0.882 (0.841, 0.926) | 0.920 (0.843, 1.005) | 0.958 (0.914, 1.005) |
| Levels 0.05 to 0.95, trapezoid weights | 22,833 | 690 | 0.886 (0.848, 0.926) | 0.919 (0.839, 1.007) | 0.953 (0.896, 1.013) |
| 14 or more valid days | 23,664 | 717 | 0.884 (0.843, 0.926) | 0.915 (0.838, 1.000) | 0.955 (0.911, 1.000) |
| 60 or more valid days | 21,554 | 659 | 0.885 (0.842, 0.929) | 0.912 (0.833, 0.998) | 0.951 (0.905, 0.999) |
| Each month weighted equally | 22,743 | 688 | 0.885 (0.843, 0.928) | 0.929 (0.850, 1.015) | 0.966 (0.924, 1.011) |
| Monthly quantile functions, 3 or more months with 10 valid days | 21,486 | 659 | 0.903 (0.865, 0.943) | 0.892 (0.791, 1.005) | 0.892 (0.822, 0.969) |
| No EHR-site strata | 22,833 | 690 | 0.884 (0.843, 0.927) | 0.924 (0.847, 1.008) | 0.960 (0.915, 1.007) |
| Every EHR source as its own stratum | 22,833 | 690 | 0.887 (0.846, 0.930) | 0.932 (0.856, 1.015) | 0.964 (0.920, 1.010) |
| Small sites pooled within census division | 22,833 | 690 | 0.884 (0.843, 0.927) | 0.925 (0.848, 1.009) | 0.960 (0.915, 1.007) |

Hazard ratios (95% CI) for 1,000 more steps/day. Models adjust for the main covariates with EHR-site strata (sites with fewer than 300 participants pooled nationally), without BMI and heart rate, unless stated otherwise.

#### Mean against distribution

The full quantile function fitted better than mean steps alone (difference in Akaike information criterion 4.2, Supplementary Table 8). Adding the day-to-day SD to the mean did not help. A score for the weight of the tails against the middle, orthogonal to the mean, was associated with lower risk (HR per SD 0.88, CI (0.80, 0.96)). The distribution therefore adds modest information, concentrated in a person's least active days.

**Supplementary Table 8: Mean daily steps against the full step distribution (type 2 diabetes).**

| Step term | Effective df | Log partial likelihood | AIC | $\Delta$AIC |
| --- | --- | --- | --- | --- |
| Covariates only | 17.0 | -4273.1 | 8580.2 | 62.4 |
| Mean steps | 18.0 | -4243.4 | 8522.8 | 5.1 |
| Quadratic coefficient function | 20.0 | -4239.3 | 8518.7 | 0.9 |
| Mean and SD of daily steps | 19.0 | -4243.3 | 8524.7 | 6.9 |
| First three functional principal components | 20.0 | -4238.9 | 8517.8 | 0.0 |
| Full quantile function (smooth $\beta(p)$) | 20.0 | -4239.3 | 8518.6 | 0.8 |

AIC, Akaike information criterion. $\Delta$AIC, difference from the best model. Models adjust for the main covariates with EHR-site strata, without BMI and heart rate.

##### Body mass index

BMI may lie on the path from activity to disease, so we report models with and without it. Without heart rate, BMI moved the diabetes HR for 1,000 more steps on every day from 0.882 to 0.899 and the hypertension HR from 0.941 to 0.950. With resting heart rate, the corresponding changes were 0.893 to 0.907 and 0.947 to 0.955. Each 5 kg/m$^2$ of BMI was associated with HRs of 1.85 (1.60, 2.13) for diabetes and 1.35 (1.23, 1.49) for hypertension. BMI was missing for 29.6% and 40.4% of the two samples and entered with a missing indicator.

#### Supplementary Note 5. Confounding, detection and lag

Smoking and alcohol, testing intensity, daily weather, day length and sleep left the diabetes HR for 1,000 more steps on every day between 0.876 and 0.906 (Supplementary Table 12). For hypertension, testing intensity left the HR at 0.941. Among participants with sleep data, sleep duration, efficiency, timing and regularity moved the HR from 0.891 to 0.894. Sleep therefore did not explain the step association.

##### Proportional hazards and lags

The step associations met the proportional hazards assumption (Supplementary Table 9). The resting heart-rate association with type 2 diabetes was stronger in the first 2 years of follow-up than later (P = 0.006), as expected if early disease raises heart rate before diagnosis. It remained strong with the exposure lagged by 2 years (Supplementary Table 10). Seven of the eight primary contrasts passed Holm correction (Supplementary Table 11).

**Supplementary Table 9: Proportional hazards: hazard ratios in the first 2 years of follow-up and later.**

| Outcome and exposure | Events, first 2 years | Events, later | HR, first 2 years | HR, later | P, equal HRs |
| --- | --- | --- | --- | --- | --- |
| Type 2 diabetes, mean daily steps (per 1,000) | 232 | 458 | 0.933 (0.891, 0.976) | 0.947 (0.917, 0.979) | 0.578 |
| Type 2 diabetes, mean resting HR (per 10 bpm) | 232 | 458 | 1.909 (1.636, 2.228) | 1.465 (1.299, 1.651) | 0.006 |
| Hypertension, mean daily steps (per 1,000) | 371 | 983 | 0.941 (0.909, 0.975) | 0.966 (0.946, 0.987) | 0.208 |
| Hypertension, mean resting HR (per 10 bpm) | 371 | 983 | 1.351 (1.185, 1.539) | 1.207 (1.107, 1.317) | 0.150 |

Follow-up split at 2 years with delayed entry. Models with mean daily steps, mean resting heart rate, their interactions with the later period, the main covariates and BMI, stratified by EHR site.

#### Supplementary Note 6. Resting, sleep and wake heart rate

##### Definition of daily resting heart rate

Daily resting heart rate was the 5th percentile of each day's minute heart rate, a daily minimum that is robust to single low readings. Supplementary Tables 13 and 14 compare it with five other

#### Supplementary Table 10: Exposure lagged by 1 or 2 years.

| Model and lag | Participants | Events | Steps, every day; or sleep HR | Resting HR; or wake minus sleep |
|---|---|---|---|---|
| *Type 2 diabetes* | | | | |
| Main exposure model, lag 0 year | 22,833 | 690 | 0.907 (0.864, 0.952) | 1.622 (1.470, 1.790) |
| Main exposure model, lag 1 year | 15,489 | 588 | 0.918 (0.875, 0.963) | 1.591 (1.429, 1.772) |
| Main exposure model, lag 2 years | 13,262 | 458 | 0.893 (0.840, 0.949) | 1.452 (1.284, 1.643) |
| Sleep model, lag 1 year: sleep HR, wake minus sleep | 12,479 | 464 | 1.561 (1.396, 1.746) | 1.230 (1.008, 1.502) |
| Sleep model, lag 2 years: sleep HR, wake minus sleep | 10,516 | 363 | 1.439 (1.265, 1.638) | 1.193 (0.943, 1.510) |
| *Hypertension* | | | | |
| Main exposure model, lag 0 year | 12,908 | 1,354 | 0.955 (0.929, 0.982) | 1.248 (1.159, 1.345) |
| Main exposure model, lag 1 year | 9,845 | 1,202 | 0.954 (0.926, 0.984) | 1.241 (1.146, 1.344) |
| Main exposure model, lag 2 years | 8,480 | 983 | 0.968 (0.936, 1.001) | 1.174 (1.075, 1.283) |
| Sleep model, lag 1 year: sleep HR, wake minus sleep | 7,872 | 973 | 1.212 (1.118, 1.314) | 0.966 (0.843, 1.107) |
| Sleep model, lag 2 years: sleep HR, wake minus sleep | 6,712 | 799 | 1.154 (1.054, 1.263) | 0.965 (0.827, 1.126) |

Lagged models drop the first 1 or 2 years of follow-up and restart time at the lag. Main exposure model: step quantile function and mean daily resting heart rate, covariates, BMI, EHR-site strata, full risk set. Sleep model: sleep heart rate and wake minus sleep difference (Supplementary Note 6). Steps per 1,000/day, heart rates per 10 bpm.

#### Supplementary Table 11: Primary contrasts with Holm correction.

| Outcome and contrast | HR (95% CI) | P | Holm-adjusted P |
|---|---|---|---|
| Type 2 diabetes: Steps +1,000/day on every day | 0.904 (0.864, 0.946) | $<0.001$ | $<0.001$ |
| Type 2 diabetes: Daily resting HR +10 bpm on every day | 1.595 (1.431, 1.778) | $<0.001$ | $<0.001$ |
| Hypertension: Steps +1,000/day on every day | 0.959 (0.932, 0.986) | 0.004 | 0.011 |
| Hypertension: Daily resting HR +10 bpm on every day | 1.211 (1.116, 1.315) | $<0.001$ | $<0.001$ |
| Type 2 diabetes: Sleep HR +10 bpm | 1.581 (1.427, 1.752) | $<0.001$ | $<0.001$ |
| Type 2 diabetes: Wake minus sleep +10 bpm | 1.216 (1.013, 1.459) | 0.036 | 0.071 |
| Hypertension: Sleep HR +10 bpm | 1.221 (1.131, 1.317) | $<0.001$ | $<0.001$ |
| Hypertension: Wake minus sleep +10 bpm | 0.994 (0.872, 1.132) | 0.928 | 0.928 |

Eight contrasts declared before the final analysis. Steps and daily resting heart rate from the main exposure model with the resting heart-rate distribution, before the state effect was added. Sleep heart rate and wake minus sleep difference entered together (Supplementary Note 6). All other contrasts received Benjamini–Hochberg q values within their model family.

#### Supplementary Table 12: Confounding, detection and weather checks for type 2 diabetes.

| Model | Participants | Events | HR, 1,000 more steps on every day |
|---|---|---|---|
| Primary | 22,833 | 690 | 0.882 (0.841, 0.926) |
| + smoking and alcohol | 22,833 | 690 | 0.885 (0.844, 0.928) |
| + smoking and alcohol, surveys answered by the landmark | 12,119 | 138 | 0.906 (0.827, 0.993) |
| + testing intensity | 22,833 | 690 | 0.876 (0.835, 0.920) |
| Steps adjusted for daily weather | 22,833 | 690 | 0.886 (0.846, 0.928) |
| Steps adjusted for day length | 22,833 | 690 | 0.882 (0.840, 0.925) |
| Steps adjusted for weather and day length | 22,833 | 690 | 0.886 (0.846, 0.928) |
| Sleep subset, without sleep measures | 18,879 | 532 | 0.891 (0.846, 0.938) |
| Sleep subset, + sleep duration, efficiency, timing and regularity | 18,879 | 532 | 0.894 (0.847, 0.945) |

Models adjust for the main covariates with EHR-site strata, without BMI and heart rate. Testing intensity, EHR visit days in the 2 years before baseline, and visit, blood-pressure and glucose or HbA1c test days in the exposure year, each on a log scale.

definitions among participants with sleep logs. On a typical day, most of the minutes at or below the daily resting heart rate fell inside the sleep window, although the window covered less than a third of the day's minutes. Daily resting heart rate lay about 1 bpm above the 5th percentile of the same day's sleeping minutes and about 4.5 bpm below that of its waking minutes. It had the largest likelihood ratio of the six definitions for both outcomes. Entered together with the lowest sleeping or the lowest waking heart rate, it kept its association and the other definition did not.

#### Shape of the resting heart-rate distribution

Against the mean resting heart rate, the full distribution improved the fit for hypertension (likelihood ratio 13.1 on about 2.1 degrees of freedom, $P = 0.002$) but not for diabetes (1.2 on about 2.0, $P = 0.54$). The step estimates barely changed between the two forms (diabetes 0.904 and 0.900, hypertension 0.959 and 0.954).

#### Sleep and wake heart rate

Sleep and wake heart rate pooled all heart-rate minutes of the exposure year inside and outside each night's main sleep window. The analyses used participants with at least 30 sleep-classified days. These were similar to the rest of each risk set, except that more of them had received their device from the program (Supplementary Table 15). In this subset, the main exposure model gave a step HR of 0.917 (0.872, 0.965) and a resting heart-rate HR of 1.699 (1.520, 1.898) for type 2 diabetes, close to the full risk set. Sleep and wake medians correlated at 0.85, so we entered sleep heart rate with the wake minus sleep difference, which correlated with sleep heart rate at $-0.15$ (diabetes) and $-0.20$ (hypertension). Supplementary Table 16 gives the estimates and their sensitivity analyses, and Supplementary Table 17 the prevalence of the clinical conditions.

**Supplementary Table 13: Daily resting heart rate against other heart-rate definitions.**

| Definition | Mean (SD), bpm | HR per 10 bpm | Likelihood ratio |
| --- | --- | --- | --- |
| *Type 2 diabetes* | | | |
| Daily resting HR (5th percentile of each day's minutes), main | 61.2 (8.1) | 1.697 (1.519, 1.897) | 84.6 |
| Sleeping minutes, median | 64.9 (8.7) | 1.532 (1.394, 1.684) | 69.3 |
| Sleeping minutes, 5th percentile | 56.7 (7.6) | 1.645 (1.463, 1.849) | 67.4 |
| Waking minutes, 5th percentile | 63.3 (7.9) | 1.671 (1.491, 1.872) | 76.2 |
| Waking minutes, median | 78.0 (9.4) | 1.506 (1.366, 1.659) | 67.0 |
| All minutes, mean | 76.2 (8.6) | 1.587 (1.429, 1.763) | 73.1 |
| *Hypertension* | | | |
| Daily resting HR (5th percentile of each day's minutes), main | 61.4 (7.9) | 1.255 (1.155, 1.365) | 28.3 |
| Sleeping minutes, median | 65.0 (8.5) | 1.222 (1.135, 1.316) | 26.9 |
| Sleeping minutes, 5th percentile | 56.7 (7.4) | 1.246 (1.141, 1.361) | 23.7 |
| Waking minutes, 5th percentile | 63.8 (7.7) | 1.248 (1.145, 1.360) | 25.3 |
| Waking minutes, median | 78.8 (9.0) | 1.172 (1.090, 1.259) | 18.6 |
| All minutes, mean | 76.9 (8.2) | 1.196 (1.106, 1.292) | 20.2 |

Participants with at least 30 sleep-classified days (type 2 diabetes 19,182 with 544 events, hypertension 10,599 with 1,092 events). Each definition is the person's mean over the exposure year (daily resting heart rate) or a summary of all minutes of that kind in the year, entered alone with the step quantile function, covariates and BMI, stratified by EHR site. Likelihood ratio against the model without a heart-rate term, 1 degree of freedom.

**Supplementary Table 14: When the daily minimum occurs.**

| | Type 2 diabetes | Hypertension |
|---|---|---|
| *A. Where the daily minimum falls (sleep-classified days)* | | |
| Sleep-classified days per participant, median (IQR) | 275 (136 to 348) | 274 (136 to 348) |
| Share of the day's minutes in the sleep window, median (IQR) | 0.30 (0.26 to 0.33) | 0.30 (0.26 to 0.33) |
| Share of minutes at or below the daily resting HR in the sleep window, median (IQR) | 0.75 (0.60 to 0.85) | 0.76 (0.62 to 0.86) |
| Participants with this share above 0.5 (%) | 85.9 | 87.7 |
| Share of days on which most of these minutes were in the sleep window, median (IQR) | 0.80 (0.64 to 0.90) | 0.82 (0.67 to 0.91) |
| Daily resting HR minus daily 5th percentile of sleeping minutes, mean (SD), bpm | +1.0 (1.1) | +1.1 (1.0) |
| Daily resting HR minus daily 5th percentile of waking minutes, mean (SD), bpm | −4.4 (2.6) | −4.7 (2.6) |
| Correlation of daily resting HR with daily 5th percentile of sleeping minutes | 0.98 | 0.98 |
| Within-person correlation of the two across days, median (IQR) | 0.90 (0.84 to 0.94) | 0.91 (0.85 to 0.94) |
| *B. Daily resting HR entered together with one other definition, HR per 10 bpm (95% CI)* | | |
| With sleeping minutes, 5th percentile: daily resting HR | 2.171 (1.566, 3.010) | 1.344 (1.038, 1.739) |
| sleeping minutes, 5th percentile | 0.759 (0.536, 1.073) | 0.927 (0.706, 1.218) |
| With waking minutes, 5th percentile: daily resting HR | 1.633 (1.171, 2.275) | 1.236 (0.972, 1.571) |
| waking minutes, 5th percentile | 1.043 (0.743, 1.465) | 1.018 (0.795, 1.303) |

Same participants as Supplementary Table 13. Panel A: each share is computed per day, averaged over the person's days, and summarized across participants. Panel B: the 5th percentiles of all sleeping and of all waking minutes in the year, as in Supplementary Table 13. Each model contains both definitions, the step quantile function, covariates and BMI, stratified by EHR site.

**Supplementary Table 15: Participants with and without sleep logs.**

| Characteristic | Type 2 diabetes risk set | | Hypertension risk set | |
|---|---|---|---|---|
| | Sleep subset | Rest | Sleep subset | Rest |
| Participants | 19,182 | 3,651 | 10,599 | 2,309 |
| Events | 544 | 146 | 1,092 | 262 |
| Incidence per 1,000 person-years | 9.3 | 9.2 | 30.0 | 26.3 |
| Age (years), median (IQR) | 55 (40 to 68) | 53 (37 to 64) | 49 (35 to 62) | 48 (34 to 61) |
| Female (%) | 68.8 | 72.0 | 72.4 | 73.2 |
| Black or African American (%) | 6.4 | 6.4 | 6.1 | 5.8 |
| Hispanic (%) | 8.5 | 8.7 | 10.1 | 10.2 |
| WEAR (%) | 41.5 | 19.3 | 32.8 | 15.9 |
| BMI, median (IQR) | 27.7 (24.1 to 32.6) | 27.5 (24.0 to 32.1) | 26.7 (23.5 to 31.3) | 26.6 (23.7 to 31.0) |
| Mean daily steps, median (IQR) | 7,329 (5,278 to 9,620) | 7,852 (5,951 to 10,073) | 7,862 (5,936 to 10,063) | 8,268 (6,388 to 10,363) |
| Resting HR (bpm), median (IQR) | 60.8 (55.6 to 66.5) | 62.6 (57.2 to 68.9) | 61.1 (55.9 to 66.5) | 62.4 (57.1 to 68.6) |
| Valid days, median (IQR) | 313 (197 to 356) | 219 (88 to 335) | 311 (196 to 355) | 227 (94 to 337) |

Sleep subset, at least 30 sleep-classified days in the exposure year. WEAR participants received their device from the program and more often wore it at night.

#### Supplementary Table 16: Sleep heart rate and the wake minus sleep difference.

| Model | Sleep HR +10 bpm | Wake minus sleep +10 bpm |
|---|---|---|
| *Type 2 diabetes* (19,182 participants, 544 events) | | |
| Primary: medians | 1.581 (1.427, 1.752) | 1.216 (1.013, 1.459) |
| Lowest: 5th percentiles | 1.686 (1.498, 1.898) | 1.557 (1.172, 2.070) |
| + sleep duration, efficiency, timing and regularity (n = 19,182) | 1.550 (1.399, 1.718) | 1.220 (1.015, 1.467) |
| + clinical conditions (n = 19,182) | 1.588 (1.433, 1.759) | 1.220 (1.016, 1.466) |
| Excluding clinical conditions (n = 13,130) | 1.676 (1.483, 1.894) | 1.291 (1.041, 1.602) |
| Excluding raised glucose (diabetes) or BP (hypertension) (n = 17,123) | 1.594 (1.425, 1.782) | 1.171 (0.963, 1.424) |
| Sleep midpoint 00:00 to 08:00 (n = 18,645) | 1.568 (1.414, 1.740) | 1.183 (0.983, 1.422) |
| Functional: sleeping minutes +10 bpm at every level; lowest 20%; highest 20% | 1.616 (1.441, 1.813) | 1.166 (0.950, 1.432); 1.053 (0.901, 1.230) |
| *Hypertension* (10,599 participants, 1,092 events) | | |
| Primary: medians | 1.221 (1.131, 1.317) | 0.994 (0.872, 1.132) |
| Lowest: 5th percentiles | 1.259 (1.151, 1.376) | 1.167 (0.945, 1.442) |
| + sleep duration, efficiency, timing and regularity (n = 10,599) | 1.219 (1.129, 1.316) | 0.990 (0.869, 1.128) |
| + clinical conditions (n = 10,599) | 1.219 (1.130, 1.316) | 0.994 (0.873, 1.132) |
| Excluding clinical conditions (n = 9,505) | 1.228 (1.135, 1.328) | 0.955 (0.837, 1.090) |
| Excluding raised glucose (diabetes) or BP (hypertension) (n = 8,658) | 1.235 (1.132, 1.346) | 0.993 (0.855, 1.154) |
| Sleep midpoint 00:00 to 08:00 (n = 10,329) | 1.236 (1.145, 1.335) | 0.996 (0.873, 1.135) |
| Functional: sleeping minutes +10 bpm at every level; lowest 20%; highest 20% | 1.222 (1.121, 1.333) | 1.041 (0.885, 1.224); 1.061 (0.938, 1.201) |

Sleep heart rate and the wake minus sleep difference entered together, so each hazard ratio holds the other fixed. Models include the step quantile function, covariates and BMI, stratified by EHR site. Clinical conditions: sleep apnoea or positive airway pressure therapy, heart-rate-lowering drugs, cardiovascular disease or atrial fibrillation, and thyroid disease (adjusted), or the first three (excluded). Raised glucose, glycated haemoglobin of 5.7% or more or fasting glucose of 100 mg/dL or more. Raised BP, median blood pressure of 130/80 mm Hg or more. Functional row: quantile function of sleeping-minute heart rate with the wake minus sleep difference and mean daily steps, the second column giving the lowest and highest 20% of sleeping minutes.

#### Supplementary Table 17: Clinical conditions in the two risk sets.

| Condition | Type 2 diabetes risk set, n (%) | Hypertension risk set, n (%) |
|---|---|---|
| sleep apnoea or PAP therapy by the landmark | 3,678 (16.1) | 951 (7.4) |
| HR-lowering drug around the exposure year | 3,232 (14.2) | $\leq 20$ |
| cardiovascular disease or atrial fibrillation by the landmark | 2,780 (12.2) | 385 (3.0) |
| atrial fibrillation by the landmark | 894 (3.9) | 79 (0.6) |
| thyroid disease by the landmark | 3,375 (14.8) | 1,272 (9.9) |
| HbA1c $\geq$ 5.7% or fasting glucose $\geq$ 100 mg/dL | 2,369 (10.4) | 939 (7.3) |
| median BP $\geq$ 130/80 mm Hg | 6,637 (29.1) | 2,352 (18.2) |
| HbA1c measured | 6,237 (27.3) | 2,534 (19.6) |
| BP measured | 16,212 (71.0) | 7,690 (59.6) |

Conditions and positive airway pressure (PAP) therapy recorded by the landmark. Drugs, laboratory values and blood pressure (BP) from the year before baseline to the landmark. Heart-rate-lowering drugs: beta-blockers, verapamil, diltiazem, ivabradine and digoxin. Few people in the hypertension risk set used them, because antihypertensive drugs excluded people from that risk set. Counts from 1 to 20 are shown as $\leq 20$.

#### Daily heart rate per step

Supplementary Fig. 3 and Supplementary Table 18 give the DHRPS results summarized in the main text. DHRPS follows the original definition[6].

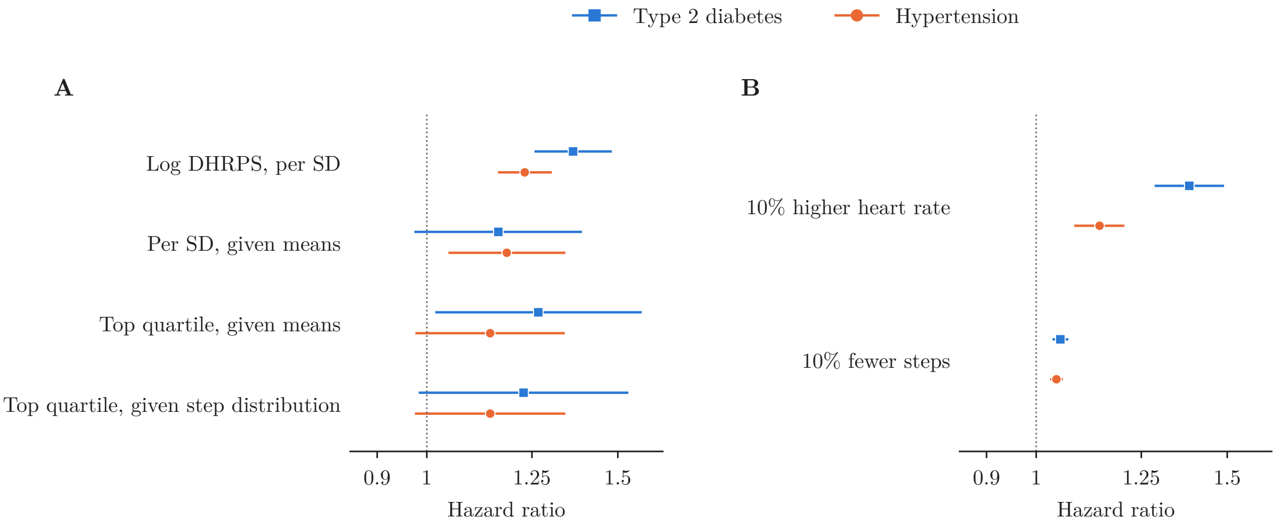


**Supplementary Fig. 3: Daily heart rate per step (DHRPS). A**, Hazard ratios per SD of log DHRPS, alone and given mean heart rate and mean steps, for the top DHRPS quartile given mean heart rate and mean steps, and for the top quartile given the step quantile function. **B**, Hazard ratios for about 10% higher mean heart rate and for about 10% fewer mean steps. Equal values would support the ratio as a summary. Bars are 95% confidence intervals.

**Supplementary Table 18: Daily heart rate per step (DHRPS).**

| Model and term | Type 2 diabetes | Hypertension |
| --- | --- | --- |
| Log DHRPS, per SD | 1.364 (1.257, 1.481) | 1.231 (1.163, 1.304) |
| Log DHRPS per SD, given mean heart rate and mean steps | 1.164 (0.974, 1.390) | 1.185 (1.047, 1.342) |
| Top DHRPS quartile, given mean heart rate and mean steps | 1.267 (1.018, 1.578) | 1.144 (0.976, 1.340) |
| Top DHRPS quartile, given mean heart rate and the step distribution | 1.228 (0.983, 1.534) | 1.144 (0.975, 1.342) |
| Log mean heart rate, +0.1 (about 10%) | 1.384 (1.286, 1.490) | 1.144 (1.084, 1.206) |
| Log mean steps, +0.1 (about 10%) | 0.950 (0.934, 0.966) | 0.958 (0.945, 0.971) |
| Test of the ratio form | $z = 7.14$, $P < 0.001$ | $z = 3.27$, $P = 0.001$ |

Hazard ratios (95% CI). DHRPS, the mean over valid days of each day's heart rate divided by that day's steps[6]. The test of the ratio form compares the coefficients of log mean heart rate and log mean steps, which are equal and opposite if a ratio of heart rate to steps is the right summary. Models adjust for the main covariates and BMI with EHR-site strata.
